# Analytical And Workflow Performance Of The Beckman Coulter Dxi 9000 With Lumi-Phos Pro: A 36-Assay Paired Comparison With The Dxi 800

**DOI:** 10.64898/2026.12.17.26370721

**Authors:** Jayesh Warade

**Affiliations:** Meenakshi Labs, Madurai, 625107 Tamilnadu, India

**Keywords:** Lumi-Phos PRO, DxI 9000, DxI 800, chemiluminescence, immunoassay, signal-to-noise ratio, time-to-first-result, method comparison, analytical sensitivity

## Abstract

**Background:** The Beckman Coulter DxI 9000 Access Immunoassay Analyzer uses Lumi-Phos PRO, an acridan-based chemiluminescent substrate developed to generate signal rapidly and improve the signal-to-noise ratio. This paper reviews the analytical and workflow benefits reported for Lumi-Phos PRO and presents a routine-laboratory comparison of paired patient results from the DxI 800 and DxI 9000.

**Methods:** This laboratory-based observational paired method-comparison study was conducted at Meenakshi Labs, Madurai. The primary study period was March 2025 – May 2026. The expanded dataset comprised 36 analytes and 757 analyte-specific paired observations. Agreement was assessed using Bland–Altman analysis and Passing–Bablok regression; Pearson correlation was reported descriptively. Manufacturer and peer-reviewed evidence on Lumi-Phos PRO and DxI 9000 workflow performance was reviewed separately.

**Results:** Across 36 assays and 757 analyte-specific paired observations, Pearson r ranged from 0.904 to 1.000; 31/36 assays had r ≥0.95. The median absolute difference between platform means was 6.2% (mean, 8.5%). Bland–Altman and Passing–Bablok analyses showed assay-specific differences. The 95% CI for the Passing–Bablok slope excluded 1 in 12 assays, while the intercept CI excluded 0 in 10. Manufacturer data report approximately five minutes shorter luminometer read time than Lumi-Phos 530 and 3–6-fold higher signal-to-noise.

**Conclusion:** Lumi-Phos PRO is designed to accelerate signal acquisition and support sensitive immunoassays on the DxI 9000. Published evidence also describes improvements in selected analytical and STAT workflow measures. In the local paired comparison, results were strongly associated overall, but the size and direction of differences varied between assays. The findings therefore provide preliminary method-comparison evidence rather than proof that results are clinically interchangeable. Each assay should be assessed against its own allowable bias and relevant clinical decision limits before patient-reporting workflows are changed.

## Introduction

Chemiluminescent immunoassays convert the energy released during a chemical reaction into measurable light. In assays that use alkaline phosphatase (ALP) as the enzyme label, the substrate system influences signal-generation kinetics, signal intensity and background emission. These characteristics are important when measuring low analyte concentrations and when rapid result availability is required, particularly in STAT workflows.

Lumi-Phos PRO is an acridan-based chemiluminescent substrate developed for the DxI 9000. The manufacturer describes a buffered formulation containing surfactant and enhancer components. Following activation by ALP, an unstable dioxetanone intermediate decomposes and releases light. The intended analytical benefits include faster signal development, improved signal-to-noise and reduced susceptibility to interference from endogenous ALP [1].

The DxI 9000 also incorporates platform-level changes, including an updated luminometer and low-volume sample and reagent handling. Performance differences between the DxI 800 and DxI 9000 therefore cannot be attributed to Lumi-Phos PRO alone unless the effect of substrate chemistry has been isolated experimentally [2,3].

This study brings together manufacturer and peer-reviewed evidence on Lumi-Phos PRO and examines paired patient-sample results from the DxI 800 and the intended DxI 9000 comparator at Meenakshi Labs, Madurai. The local analysis focuses on analyte-specific agreement and differences between platforms, while published evidence is considered separately when discussing signal-generation and workflow performance.

## Aim and objectives

### Aim

To evaluate analytical agreement between the Beckman Coulter DxI 800 and DxI 9000 across the expanded set of 36 immunoassay parameters at Meenakshi Labs, Madurai, and to interpret the local method-comparison findings alongside published and manufacturer-reported evidence on Lumi-Phos PRO and DxI 9000 performance.

The specific objectives were:

1. To compare paired patient-sample results for 36 immunoassay parameters, including the additional T3 and T4 II reports, and describe the analyte-specific sample sizes, platform means, relative differences and Pearson correlations.
2. To assess agreement between the two platforms using Bland–Altman analysis and to examine possible constant and proportional differences using Passing–Bablok regression.
3. To review manufacturer and peer-reviewed evidence relating to Lumi-Phos PRO signal generation, signal-to-noise performance, analytical sensitivity, sample and reagent volumes, analyzer throughput and time-to-first-result, distinguishing substrate-related effects from broader platform-level features.

## Materials and methods

### Study design, setting and period

This was a laboratory-based, observational, paired-sample method-comparison study with a cross-sectional analytical design. The primary study was conducted at Meenakshi Labs, Madurai, Tamil Nadu, India, during March 2025 – May 2026. Routine patient-sample results generated on the Beckman Coulter UniCel DxI 800 and were compared with DxI 9000. The unit of analysis was an analyte-specific pair of results from the same sample sequence; no intervention was assigned to patients.

### Study samples, eligibility and sample size

The study comprised patient-sample result pairs for which a numerical result was available on both platforms for the same analyte and the records could be linked by the sample sequence shown in the corresponding worksheet. A pair was included when both DxI 800 and comparator values were numeric and finite. Records without a usable result on either platform, or without a matchable sample sequence, were not included in that analyte’s analysis. No missing values were imputed.

The expanded analysis included 36 analytes and 757 analyte-specific paired observations. The number of paired samples differed by parameter and ranged from 19 to 30. The exact sample size for each assay is reported in Table 1 and repeated in the captions for Figures 3–38. The total of 757 represents the sum of analyte-specific paired observations; it should not be interpreted as 757 unique patients because one patient or specimen may contribute more than one analyte result.

**Table 1.**
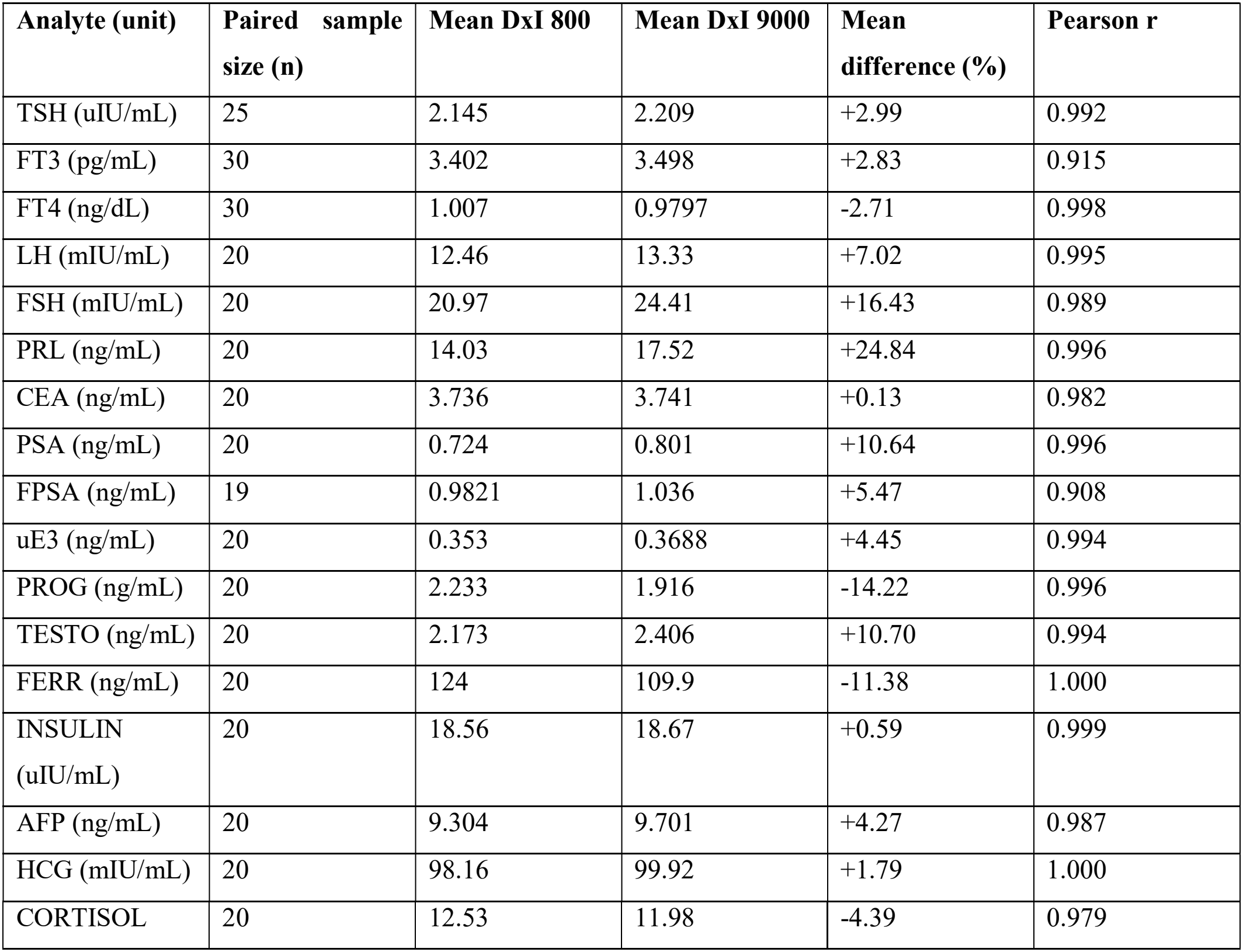
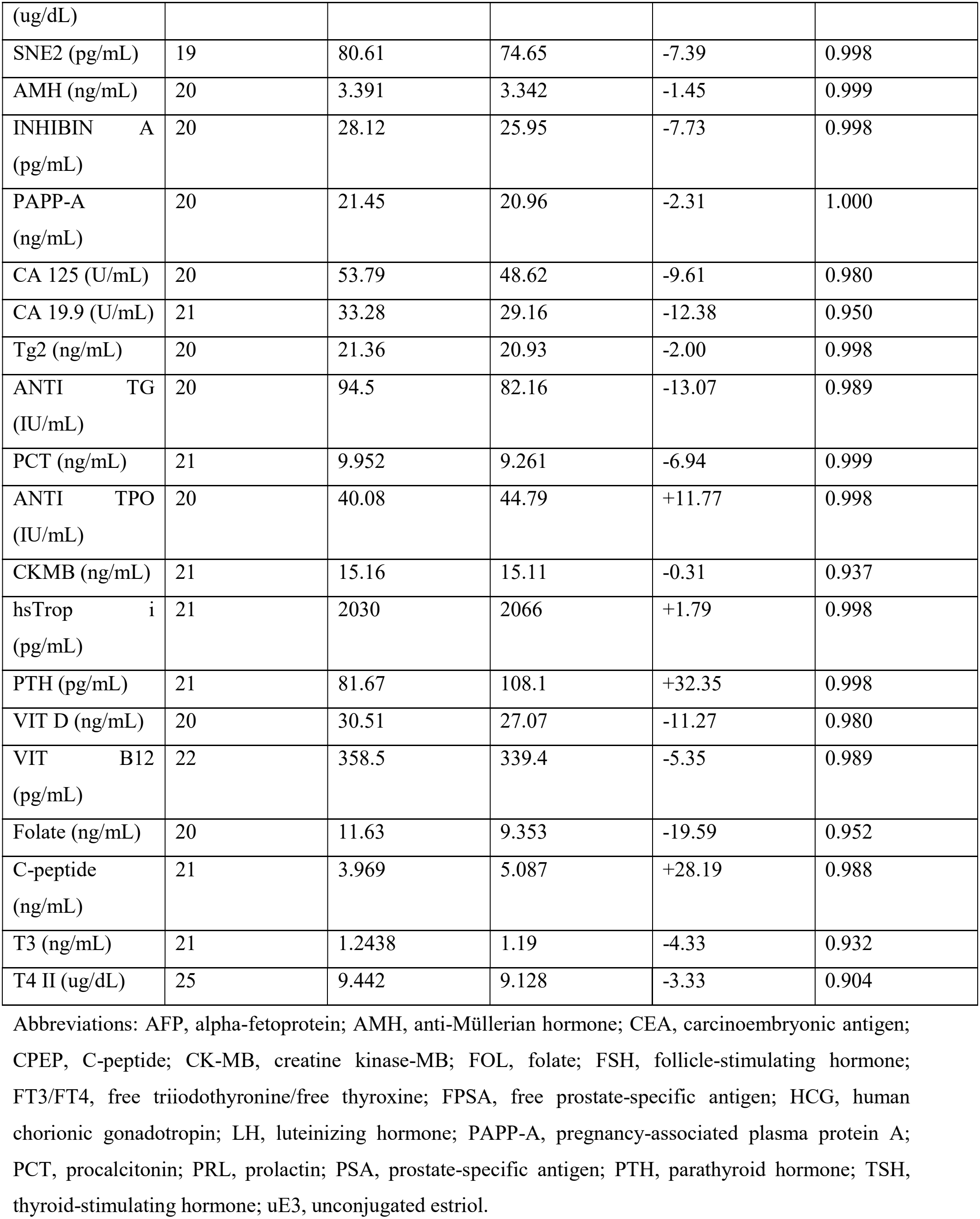
Analyte-level summary of the local paired comparison. Table 1 summarizes the number of paired results for each assay, the mean result on each analyzer, the percentage difference between platform means and the corresponding Pearson correlation coefficient. Units are reported as recorded in the source workbook.

The analyte-specific sample sizes were: TSH, (25); FT3, (30); FT4, (30); LH, (20); FSH, (20); PRL, (20); CEA (20); PSA (20); FPSA (19); uE3 (20); PROG (20); TESTO (20); FERR (20); INSULIN (20); AFP (20); HCG (20); CORTISOL (20); SNE2 (19); AMH (20); INHIBIN A (20); PAPP-A (20); CA 125 (20); CA 19.9 (21); Tg2 (20); ANTI TG (20); PCT (21); ANTI TPO (20); CKMB (21); hsTrop I (21); PTH (21); VIT D (20); VIT B12 (22); FOL (20); CPEP (21); T3 (21); T4 (25).

The sample set represents available paired records from routine laboratory work and should be regarded as a non-probability (available-case) sample. No a priori sample-size or power calculation was documented; the analyte-specific sample sizes reflect the number of eligible paired records available for analysis.

### Review of secondary information and technical documentation

In addition to the primary paired assay data, relevant technical and performance information was collected through a review of available manufacturer documentation, product specifications, technical evaluation reports and published scientific literature relating to the DxI 9000 platform and Lumi-Phos PRO chemistry. Information was extracted on the principles of chemiluminescent signal generation, signal-to-noise performance, endogenous alkaline phosphatase interference, analytical sensitivity and limits of quantification, sample and reagent volume requirements, analyzer throughput, and assay time-to-first-result.

Relevant findings from published clinical laboratory evaluations were also reviewed to provide additional context for the analytical and operational performance of the DxI 9000. Manufacturer-reported specifications and performance claims were distinguished from findings derived from peer-reviewed studies and from the primary paired-sample analysis conducted at Meenakshi Labs.

Information obtained from external documents was not treated as part of the primary patient dataset, nor was it independently revalidated as part of the present study

### Assays, platforms and data verification

The expanded analysis included 36 immunoassays performed on the Beckman Coulter DxI 800 and DxI 9000 platforms. Before statistical analysis, the data were reviewed for completeness and consistency of sample identification. Results were matched using the corresponding sample sequence numbers, and only records with numerical results available on both platforms for the same sample were retained. Incomplete records and observations without a valid paired result were excluded from the respective assay analyses. Each assay was analysed independently, and its sample size was determined by the number of valid matched result pairs available for that parameter.

The final expanded dataset comprised 36 assays and 757 analyte-specific paired observations. The number of valid pairs varied across assays, ranging from 19 to 30. The individual sample size for each analyte is presented in Table 1 and is also indicated in the corresponding Bland–Altman and Passing–Bablok regression figures (Figures 3–38).

The primary comparison was conducted at Meenakshi Labs, Madurai, during March 2025–May 2026.

### Data extraction and statistical analysis

For each analyte, paired results were extracted using the sample sequence recorded in the source worksheet. The first numeric result column was assigned to the DxI 800 and the second numeric result column to the DxI 9000. The arithmetic mean was calculated separately for each platform. Relative difference (%) was calculated as [(Mean DxI 9000 − Mean DxI 800) / Mean DxI 800] × 100. Pearson’s correlation coefficient (r) was used to describe linear association across the observed measurement range and was not interpreted as evidence of agreement.

Agreement was assessed using Bland–Altman analysis. For each pair, the difference was defined as comparator minus DxI 800, and the pair mean was calculated as the average of the two results. Mean paired difference was reported as bias, and 95% limits of agreement (LoA) were estimated as bias ±1.96 standard deviations of the paired differences. A t-based 95% confidence interval was calculated for mean bias; approximate confidence intervals for the LoA were estimated using the standard sampling-error expression.

Passing–Bablok regression was used to assess possible constant and proportional differences between platforms. The method-comparison algorithm included exclusion of slopes equal to −1 and the negative-slope shift correction. Rank-based 95% confidence intervals were calculated for the slope, and intercept confidence limits were derived from the slope confidence limits. A formal modified-CUSUM test for linearity was not performed; regression findings are therefore exploratory. Analytes were analysed separately because their units and measurement ranges differed. The method-comparison framework was guided by CLSI EP09c and established Bland–Altman and Passing–Bablok approaches [7–9].

The analytical calculations and figures were generated using scripted statistical analysis in Python. The dataset did not contain replicate precision studies, internal quality-control performance, assay-specific total allowable error (TEa), clinical decision limits, analytical measuring-range verification, LoB/LoD/LoQ verification, carryover experiments, reagent-lot information or measured assay runtime. These characteristics were not estimated from the local paired comparison.

### Review of manufacturer and published evidence

Manufacturer technical information was reviewed for Lumi-Phos PRO reaction and read characteristics, endogenous-ALP interference, selected assay LoQ values, reduced sample and reagent volumes, and analyzer throughput. A peer-reviewed clinical-laboratory evaluation published in 2026 was also reviewed for method-comparison and STAT time-to-first-result findings [1–6]. Manufacturer-reported performance is distinguished from findings in peer-reviewed literature. These external data were not treated as results generated by the local study.

## Ethical considerations and confidentiality

The analysis file used sample sequence numbers and laboratory results. No intervention to patient was made in this study. All data used was de identified. The study involves only comparison of results generated form two different analyzers.

## Results

### Paired-result comparison across 36 assays

The expanded analysis included 36 analytes and 757 analyte-specific paired observations. The median absolute percentage difference between platform means was 6.2%, and the mean absolute difference was 8.5%. For 16 assays, the difference between means was within ±5%; it was greater than 5% and up to 10% for 7 assays, and exceeded 10% for 13 assays. Positive and negative shifts were observed, showing that the direction and magnitude of the difference depended on the analyte (Figure 1).

**Figure 1.**
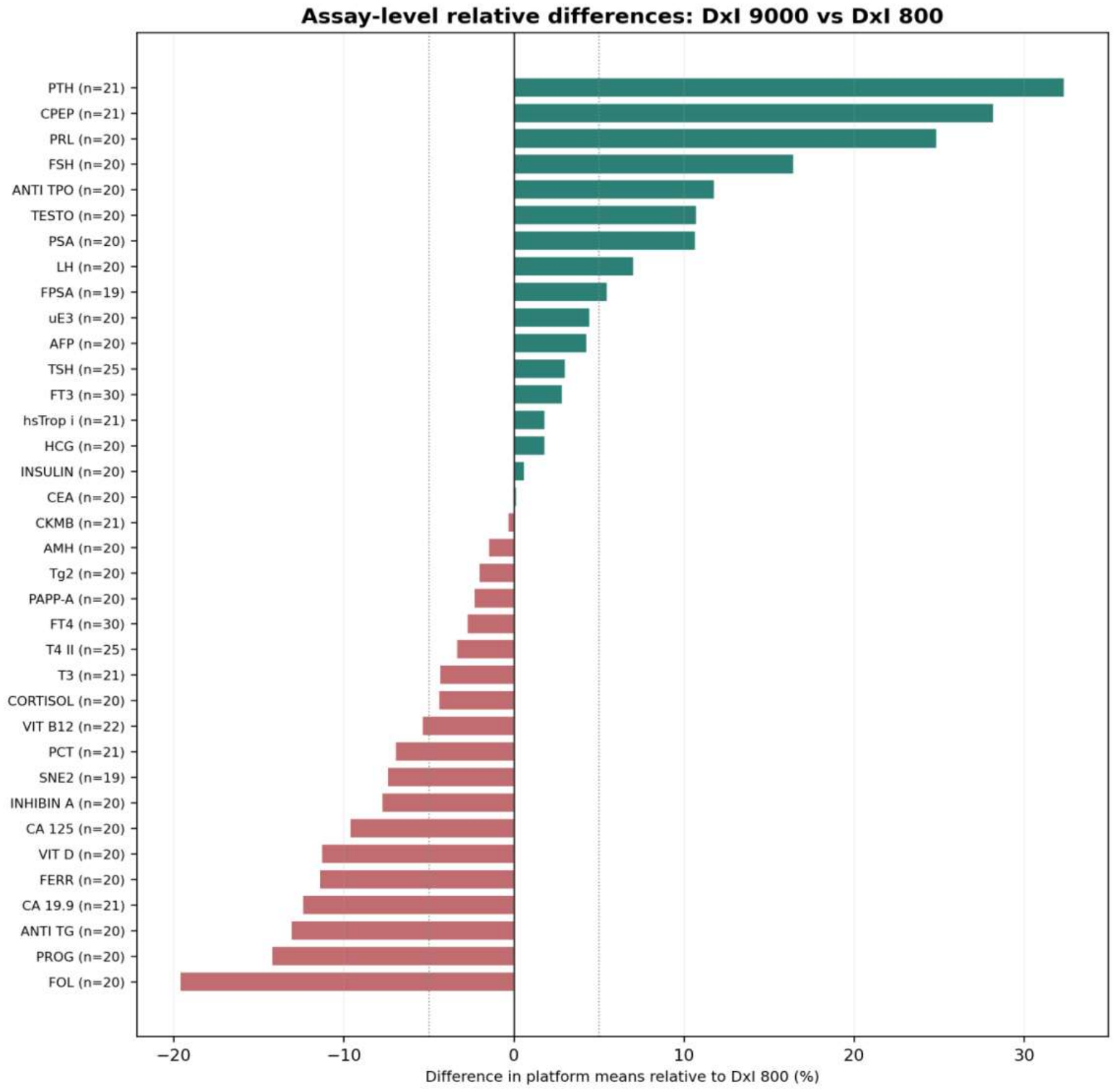
Percentage difference between the DxI 9000 and DxI 800 platform means for each analyte. Percentages were calculated from the two platform means and are not the average of individual paired percentage differences. Dashed lines mark ±5%.

Pearson r values ranged from 0.904 to 1.000, with 31 of the 36 assays showing r ≥0.95. The two additional comparisons, T3 (r=0.932) and T4 II (r=0.904), had more moderate correlations. Correlation describes whether results rise and fall together across the observed range; it does not show that the platforms agree closely or that their results are interchangeable at clinical decision concentrations.

### Analytes with larger mean differences

The largest positive differences between platform means were seen for PTH (+32.35%; Figure 32), C-peptide (+28.19%; Figure 36), prolactin (+24.84%; Figure 8), FSH (+16.43%; Figure 7), anti-TPO (+11.77%; Figure 29), testosterone (+10.70%; Figure 14) and PSA (+10.64%; Figure 10). The largest negative differences were found for folate (−19.59%; Figure 35), progesterone (−14.22%; Figure 13), anti-thyroglobulin (−13.07%; Figure 27), CA 19.9 (−12.38%; Figure 25), ferritin (−11.38%; Figure 15), vitamin D (−11.27%; Figure 33) and CA 125 (−9.61%; Figure 24). The additional T3 and T4 II comparisons showed smaller differences between means of −4.33% (Figure 37) and −3.33% (Figure 38), respectively. These percentages compare platform means; they should not be confused with the mean paired biases from Bland–Altman analysis.

### Bland–Altman agreement and Passing–Bablok regression

Bland–Altman analysis was used to examine the average paired difference and the spread of differences for individual samples. Bias varied by analyte. Examples include PTH, with a bias of +26.42 pg/mL (95% LoA, −30.59 to +83.43; Figure 32); hsTnI, +36.40 pg/mL (−463.8 to +536.6; Figure 31); folate, −2.278 ng/mL (−4.467 to −0.089; Figure 35); C-peptide, +1.119 ng/mL (+0.857 to +1.381; Figure 36); T3, −0.054 ng/mL (−0.437 to +0.329; Figure 37); and T4 II, −0.314 µg/dL (−2.009 to +1.381; Figure 38). The wide LoA for hsTnI, PTH, ferritin and anti-thyroglobulin indicate that individual paired results may differ appreciably even when correlation is high. T3 and T4 II showed comparatively modest mean differences, but their agreement and regression patterns still require assay-specific interpretation. These LoA describe the observed sample distribution and are not clinical acceptance limits.

Passing–Bablok slopes ranged from 0.807 to 1.355. The 95% CI for the slope did not include 1 in 12 assays: LH, FSH, PRL, PSA, FERR, HCG, INHIBIN A, ANTI TG, PCT, PTH, CPEP, T3. This pattern suggests proportional differences in those comparisons. The 95% CI for the intercept did not include 0 in 10 assays: TSH, FT4, PROG, FERR, INSULIN, INHIBIN A, PAPP-A, CPEP, T3, T4 II, suggesting a constant component in those regression relationships. These findings require cautious interpretation because each analyte was represented by only 19–30 pairs and no formal linearity test was conducted. The complete set of 36 analyte-wise plots is shown in Figures 3–38; numerical estimates are provided in Supplementary Table S1.

In Figures 3–38, the left panel shows the Bland–Altman plot (paired difference: DxI 9000 minus DxI 800, against the mean of the pair), and the right panel shows the Passing–Bablok regression with the identity line. Bland–Altman bias is the mean paired difference, and the LoA are calculated as bias ±1.96 SD. The regression slope and intercept are accompanied by rank-based 95% CIs. A slope CI that includes 1 or an intercept CI that includes 0 does not, by itself, demonstrate clinical interchangeability. The full numerical results are listed in Supplementary Table S1.

### Lumi-Phos PRO signal-generation characteristics

In its comparison of Lumi-Phos PRO with Lumi-Phos 530, the manufacturer reports that the luminometer read period fell from about 6.3 minutes to about 1 minute, a reduction of approximately five minutes. The same evaluation reported a 3–6-fold improvement in signal-to-noise across the assays examined. For patient samples known to contain endogenous ALP interferents, spurious signal elevations were reduced by more than 50%; the manufacturer’s summary specifically reports a 73% reduction in false-reactive results in samples with high endogenous ALP [1].

These findings point to two potential benefits: less time spent acquiring the light signal and a stronger signal relative to background. The second may be particularly useful when analyte concentrations are low and the measured signal is close to background. Reducing interference from endogenous ALP may also help prevent falsely elevated results in susceptible samples. The reported effects come from the manufacturer’s substrate comparison and should be confirmed for individual assays before being generalized to the entire menu.

### Analytical sensitivity and low-volume testing

In preliminary prototype testing, Beckman Coulter reported lower LoQ values on the DxI 9000 than on the Access 2 for selected assays: TSH, 0.002 versus 0.005 µIU/mL; hsTnI, 0.76 versus 2.9 pg/mL; and PCT, 0.003 versus 0.005 ng/mL. The report also described similar imprecision and strong correlation, but identified the results as preliminary prototype data [2].

Another manufacturer evaluation examined reduced sample and reagent volumes for TSH, total β-hCG and PSA assays on the DxI 9000. It reported up to a three-fold improvement in maximum observed LoQ and a 50% reduction in both sample and reagent volumes, while maintaining equivalent or higher signal. The studies met the acceptance criteria specified by the manufacturer [3]. Using less sample may be helpful when working with pediatric, geriatric, oncology or other specimens where volume is limited. This capability should be viewed as the result of the combined DxI 9000 design—including Lumi-Phos PRO, the updated luminometer and low-volume pipetting—not as an effect of substrate chemistry in isolation.

### Assay runtime and time-to-first-result

The manufacturer’s comparison reports an approximately five-minute reduction in the luminometer read period with Lumi-Phos PRO relative to Lumi-Phos 530 [1]. This refers to the signal-generation and measurement phase; it should not be interpreted as a five-minute reduction in total incubation time or overall laboratory turnaround time for every assay.

A peer-reviewed clinical-laboratory study published in 2026 reported shorter STAT time-to-first-result on the DxI 9000 than in historical DxI 800 workflow data for three assays. For hsTnI, the reported time decreased from 17 to 11 minutes (6 minutes; 35.3%); for β-hCG, from 18 to 12 minutes (6 minutes; 33.3%); and for PCT, from 20 to 13 minutes (7 minutes; 35.0%). These results are presented in Figure 2. The study used sequential STAT specimens and measured the time from sample loading to result availability [4]. This is a more clinically relevant workflow measure than the luminometer read period alone, although the findings relate to three assays in one laboratory and use historical rather than concurrent randomized comparison data.

**Figure 2.**
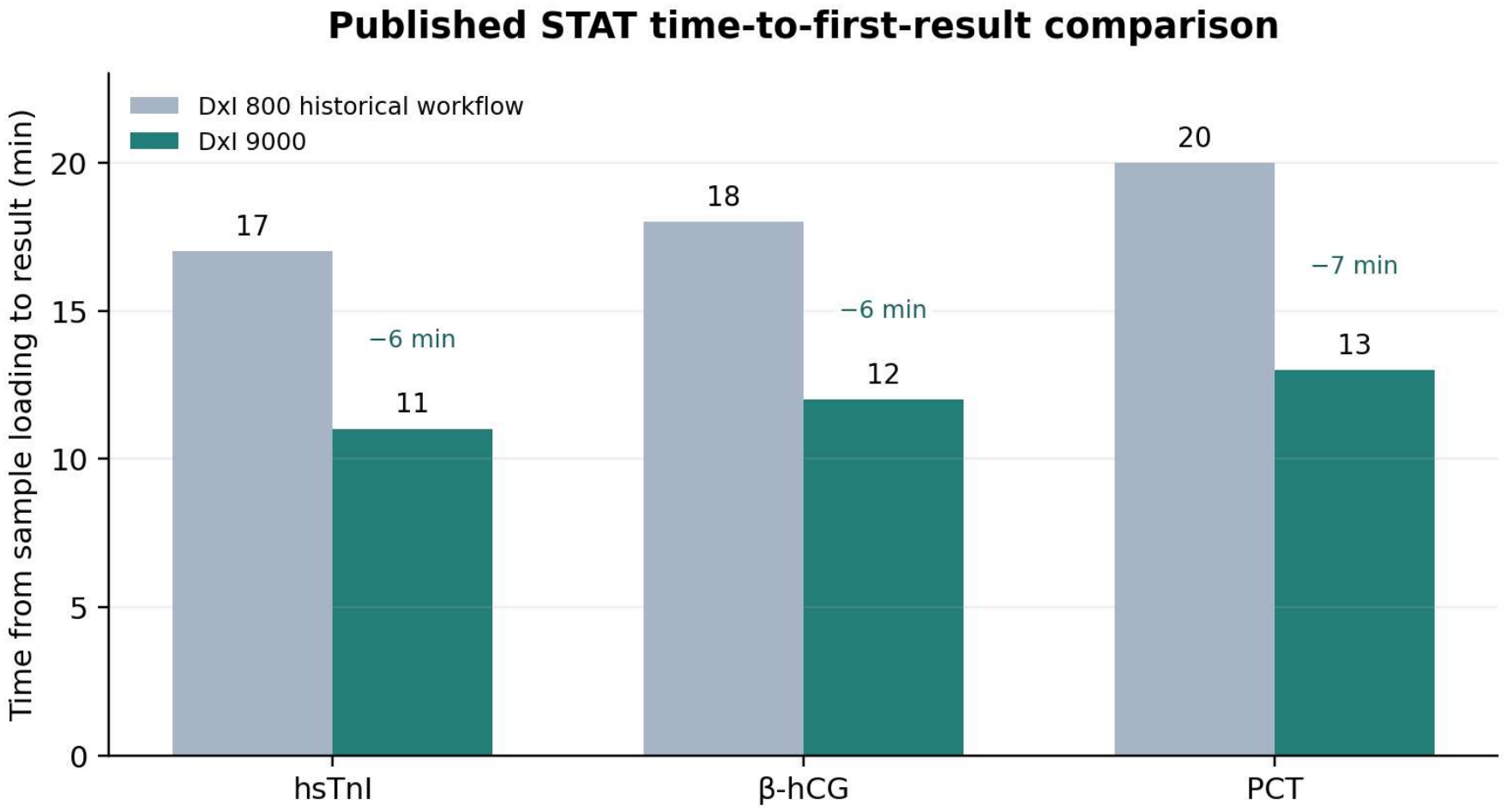
Published time-to-first-result comparison for selected STAT assays on the DxI 9000 and historical DxI 800 workflow. These timings were reported in the external study and were not measured in the supplied local dataset [4].

### Platform throughput

According to Beckman Coulter’s product information, the DxI 800 has a maximum throughput of up to 400 tests per hour, while the DxI 9000 is specified at up to 450 tests per hour. On paper, this is a 12.5% increase in maximum rate [(450 − 400)/400 × 100] [5,6]. This is an analyzer-level specification and cannot be assigned to Lumi-Phos PRO alone. The number of results a laboratory actually produces will also depend on its assay mix, one-step and multi-step protocols, STAT interruptions, loading of samples and reagents, calibration and QC requirements, instrument downtime, result verification and reporting. The stated maximum should therefore not be taken as a guarantee of 12.5% more patient reports in routine use.

The following figures present the Bland–Altman and Passing–Bablok analyses for all 36 assays. Figures 3–36 contain the original and previously added assay comparisons; the subsequently supplied T3 and T4 II comparisons are shown as Figures 37 and 38. In each figure, the left panel shows agreement and the right panel shows the regression comparison. Sample numbers are provided in the captions.

**Figure 3.**
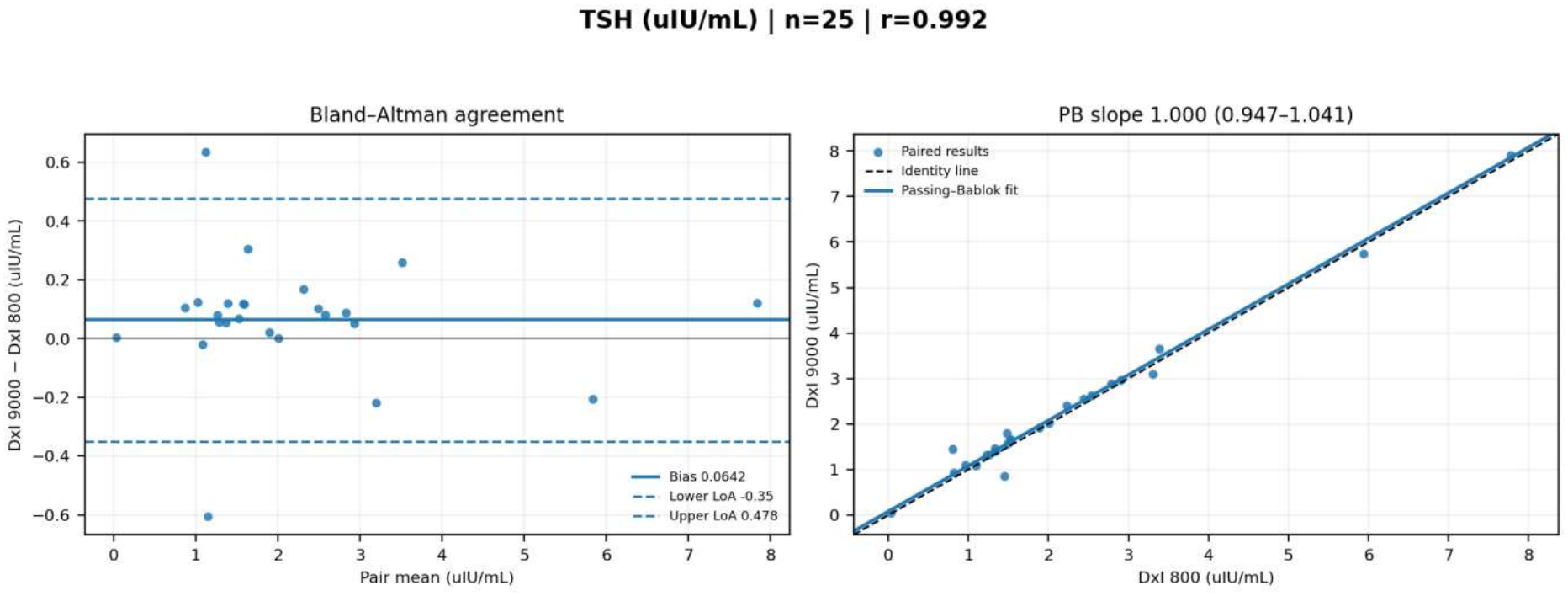
TSH (uIU/mL), n = 25.

**Figure 4.**
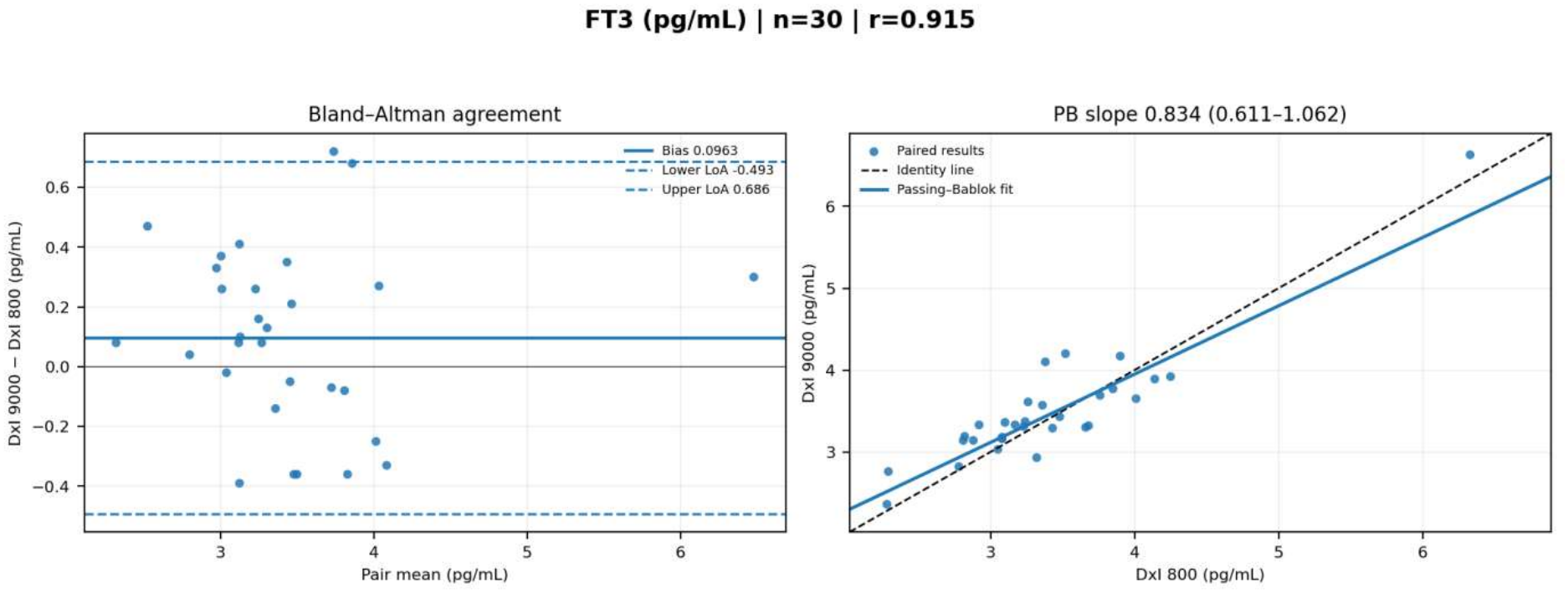
FT3 (pg/mL), n = 30.

**Figure 5.**
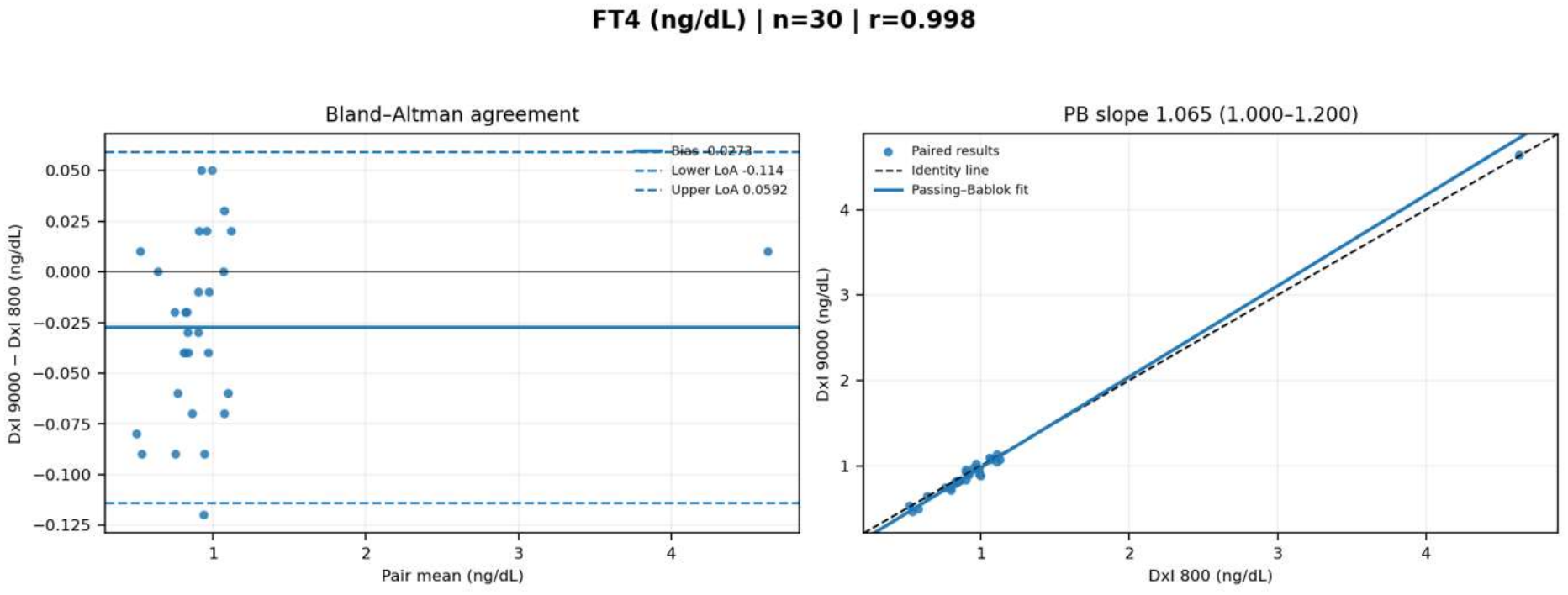
FT4 (ng/dL), n = 30.

**Figure 6.**
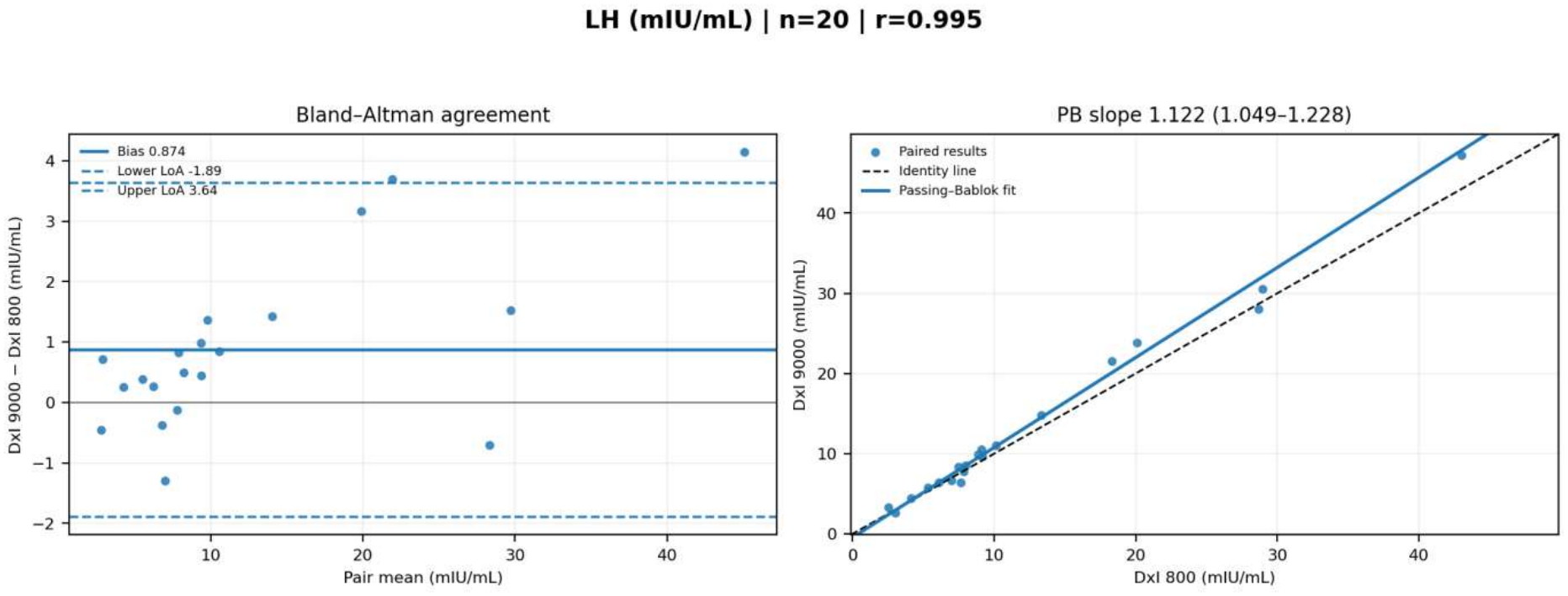
LH (mIU/mL), n = 20.

**Figure 7.**
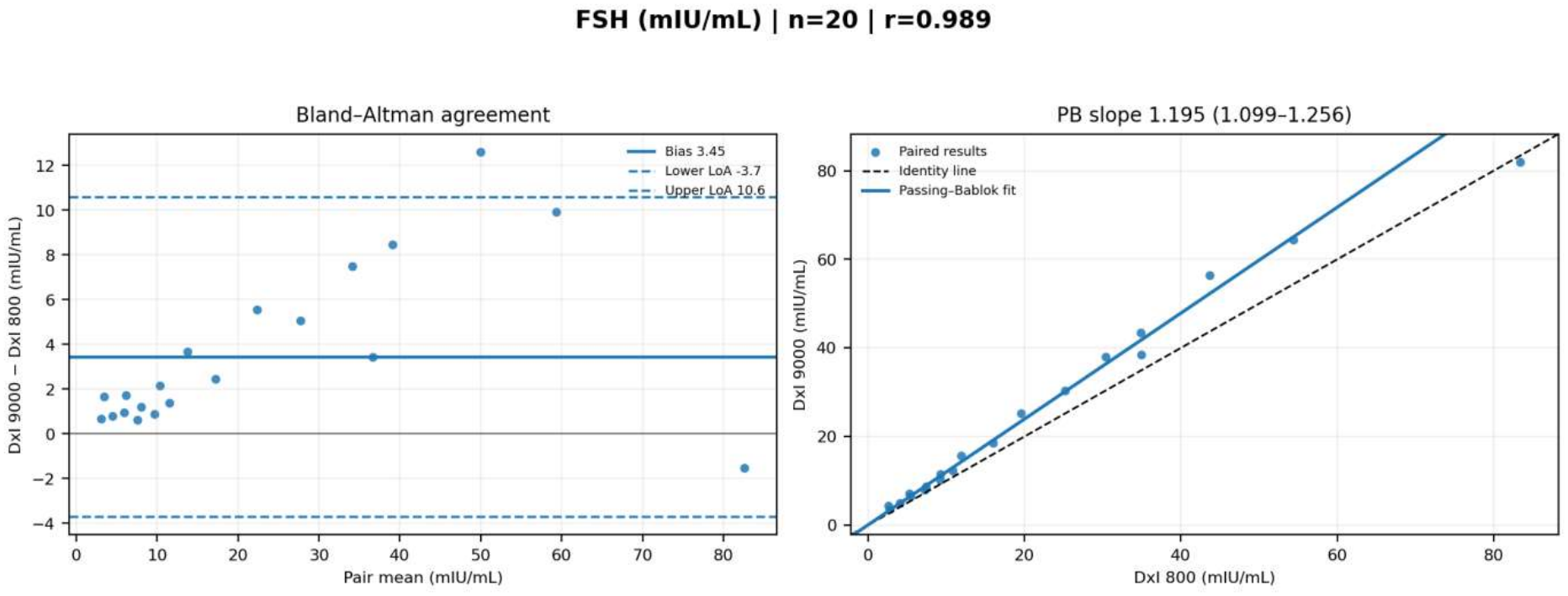
FSH (mIU/mL), n = 20.

**Figure 8.**
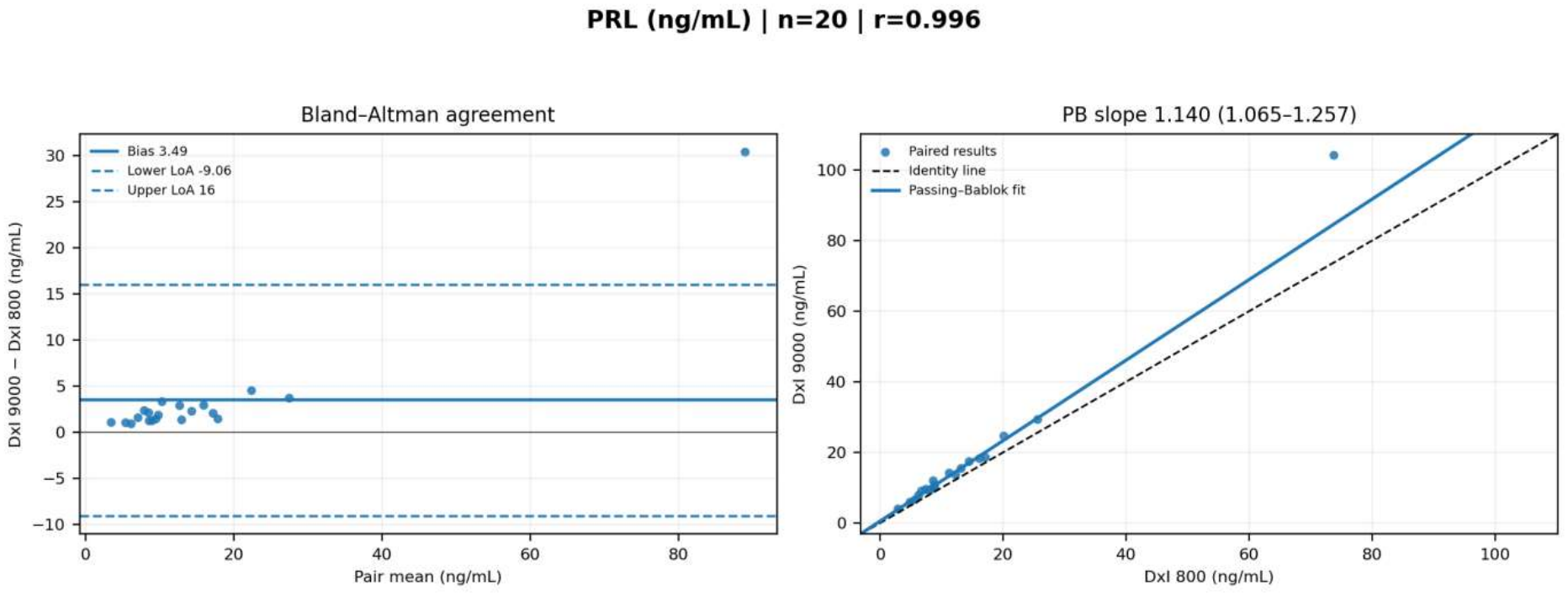
PRL (ng/mL), n = 20.

**Figure 9.**
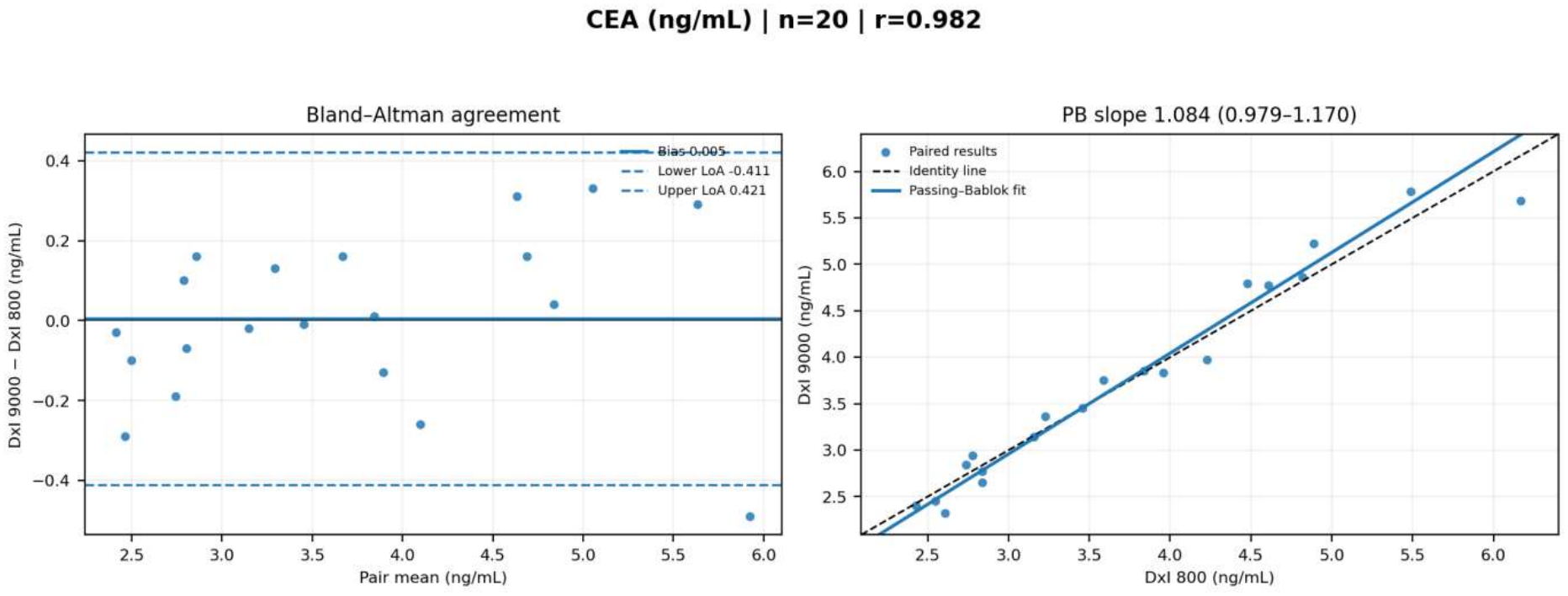
CEA (ng/mL), n = 20.

**Figure 10.**
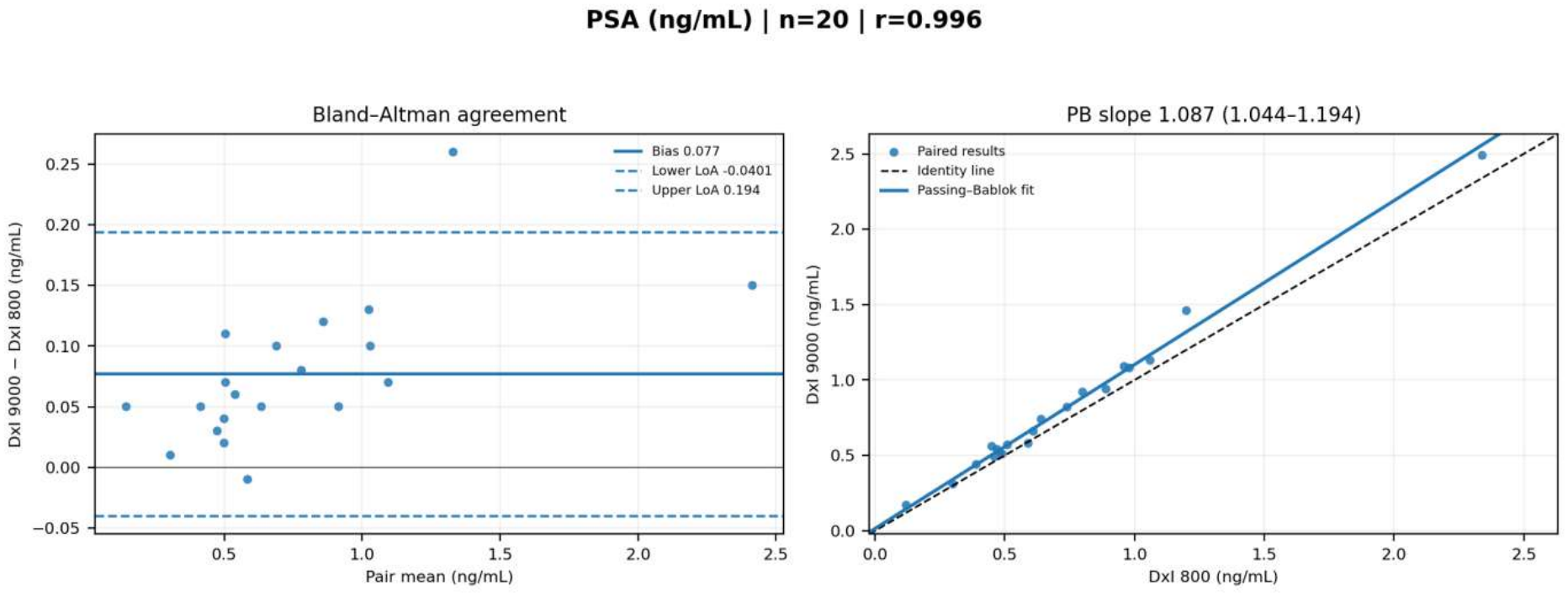
PSA (ng/mL), n = 20.

**Figure 11.**
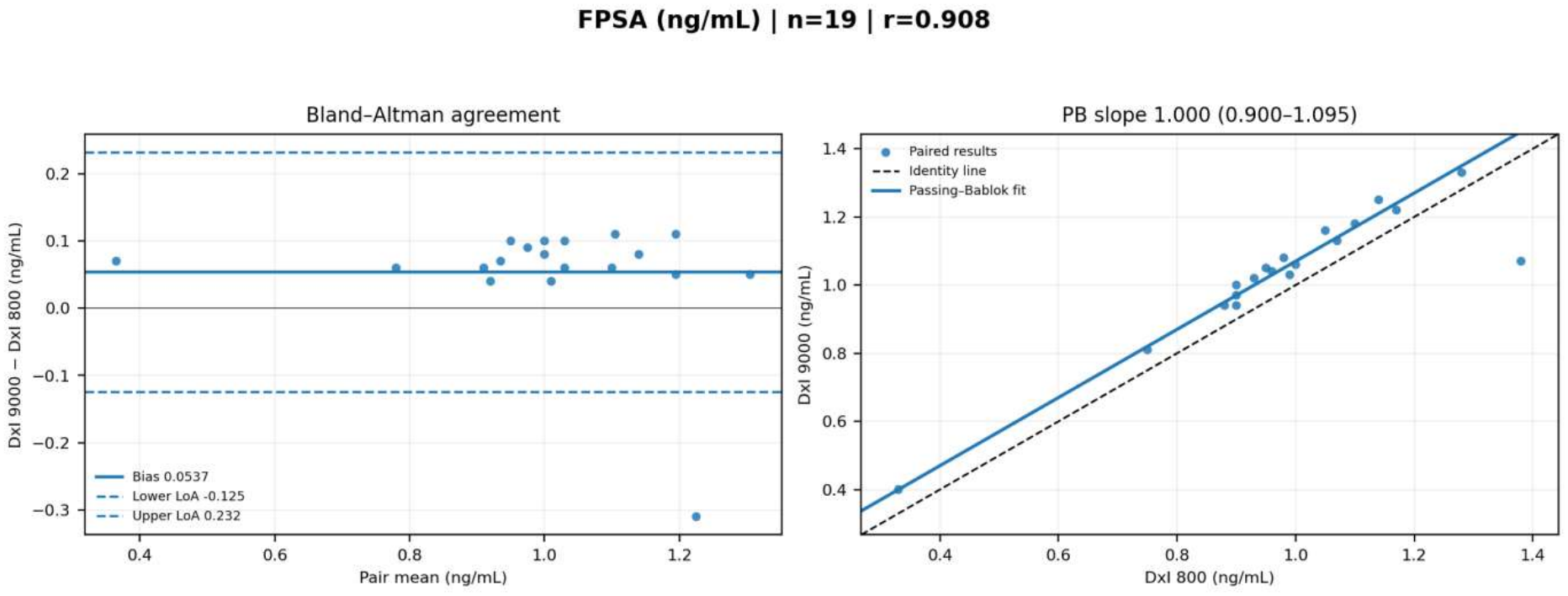
FPSA (ng/mL), n = 19.

**Figure 12.**
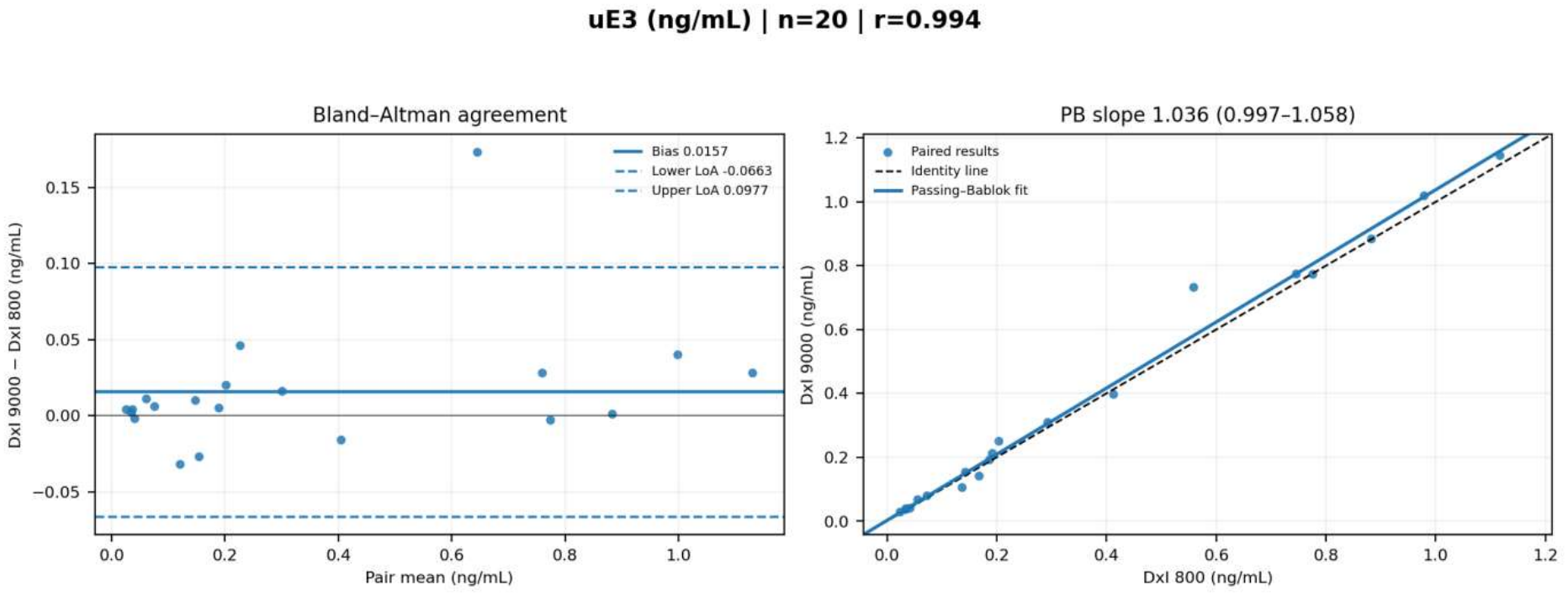
uE3 (ng/mL), n = 20.

**Figure 13.**
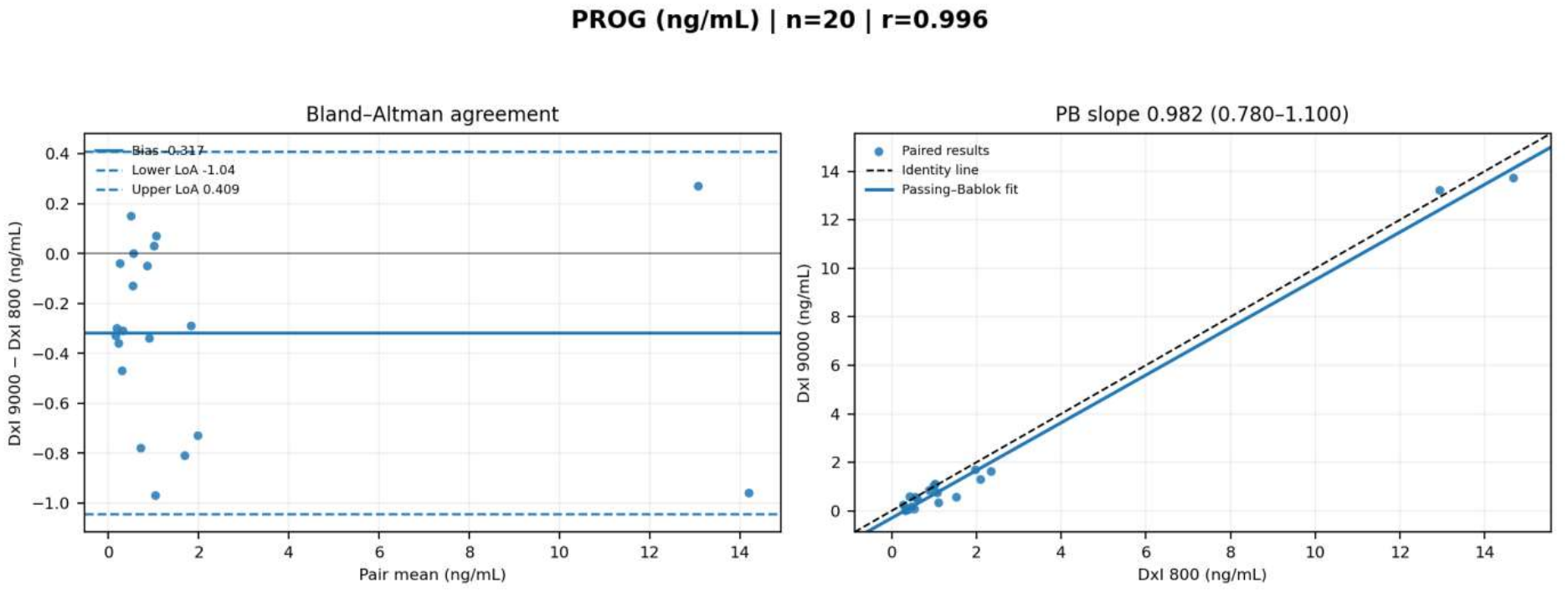
PROG (ng/mL), n = 20.

**Figure 14.**
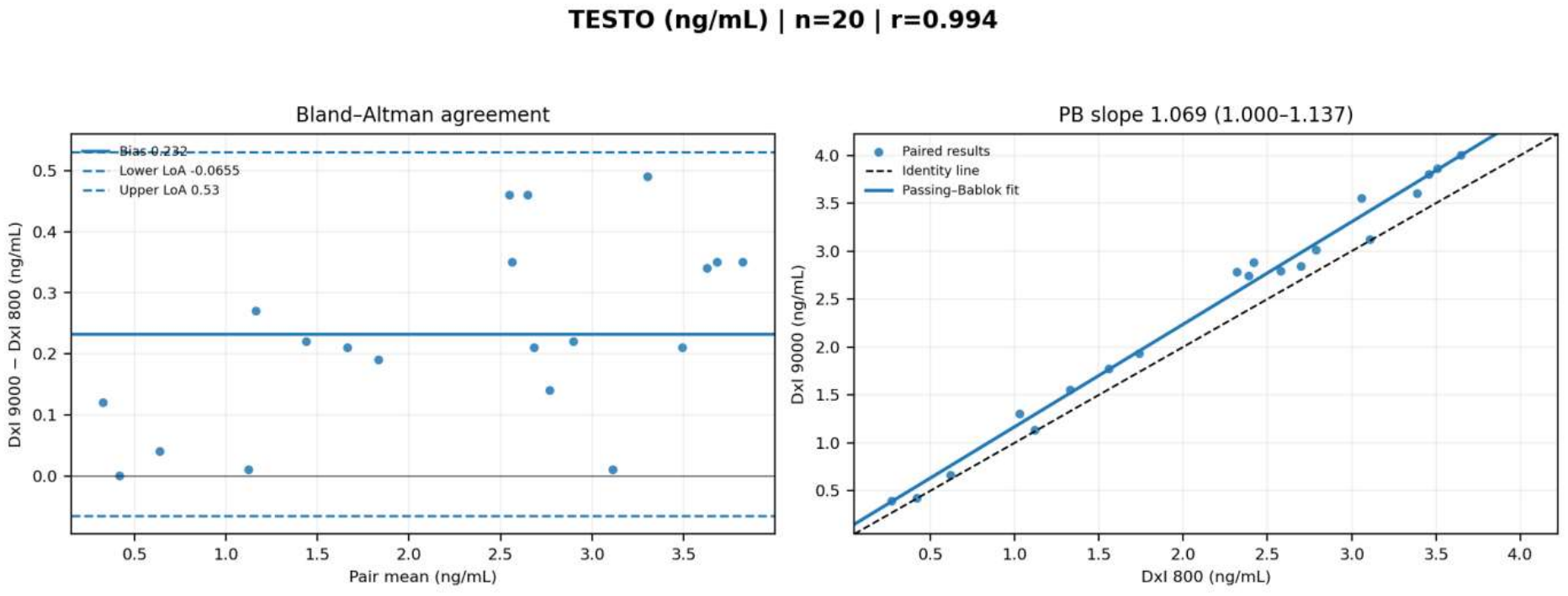
TESTO (ng/mL), n = 20.

**Figure 15.**
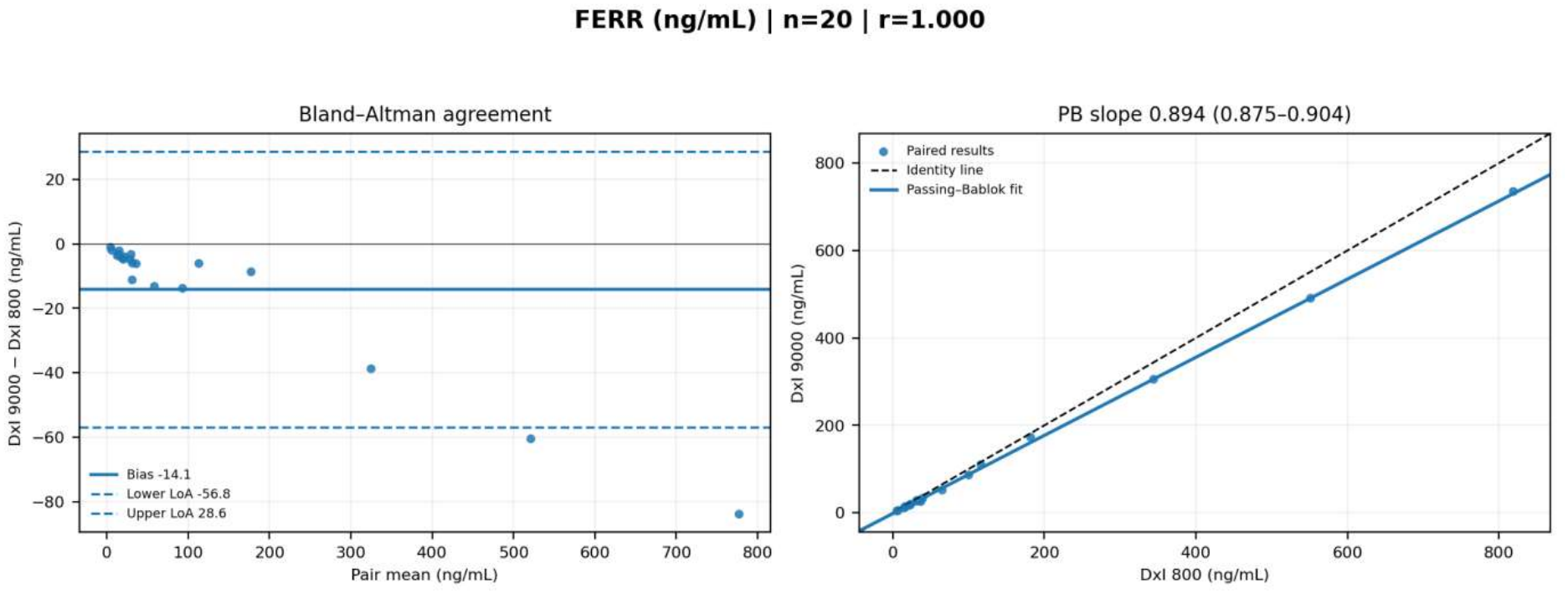
FERR (ng/mL), n = 20.

**Figure 16.**
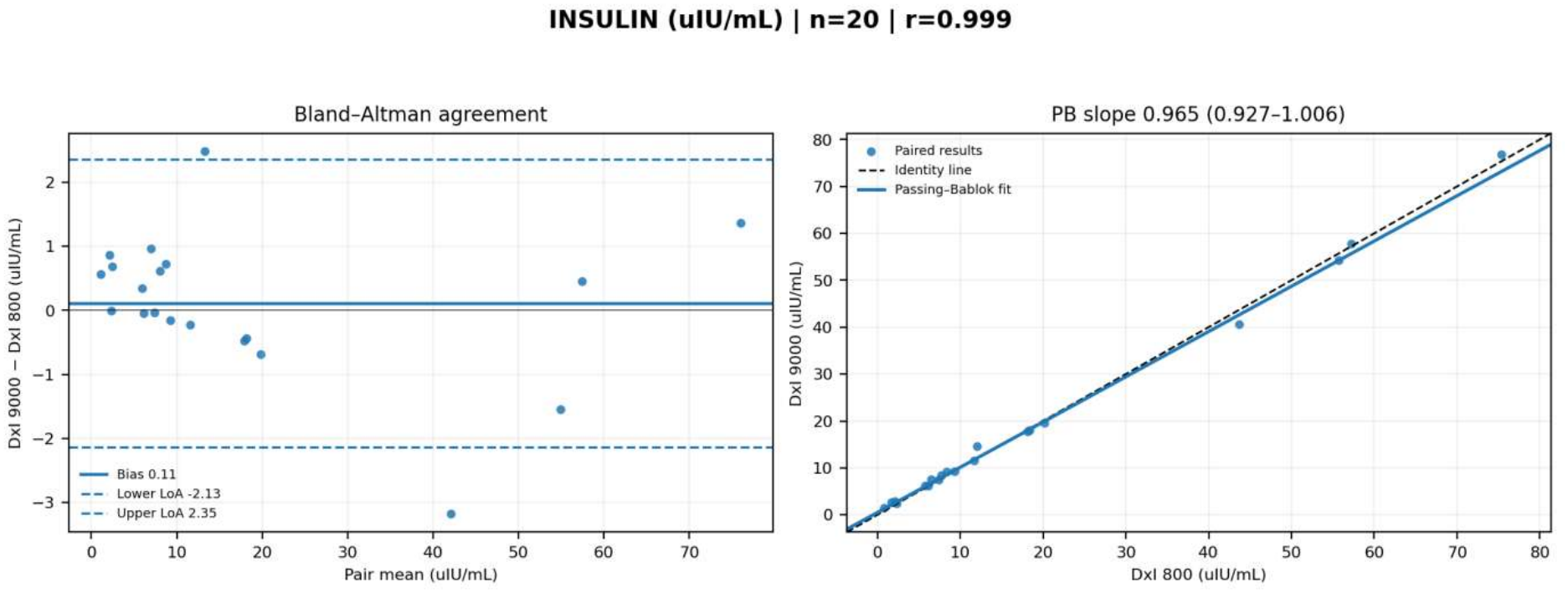
INSULIN (uIU/mL), n = 20.

**Figure 17.**
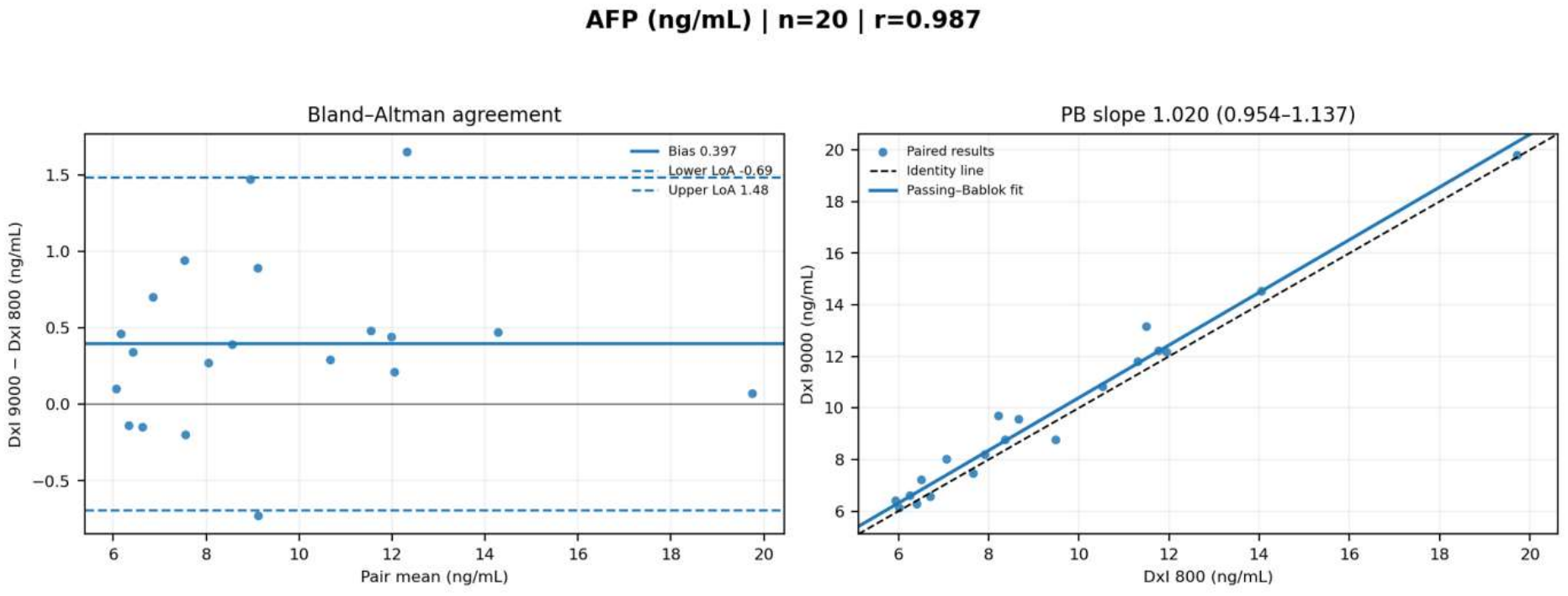
AFP (ng/mL), n = 20.

**Figure 18.**
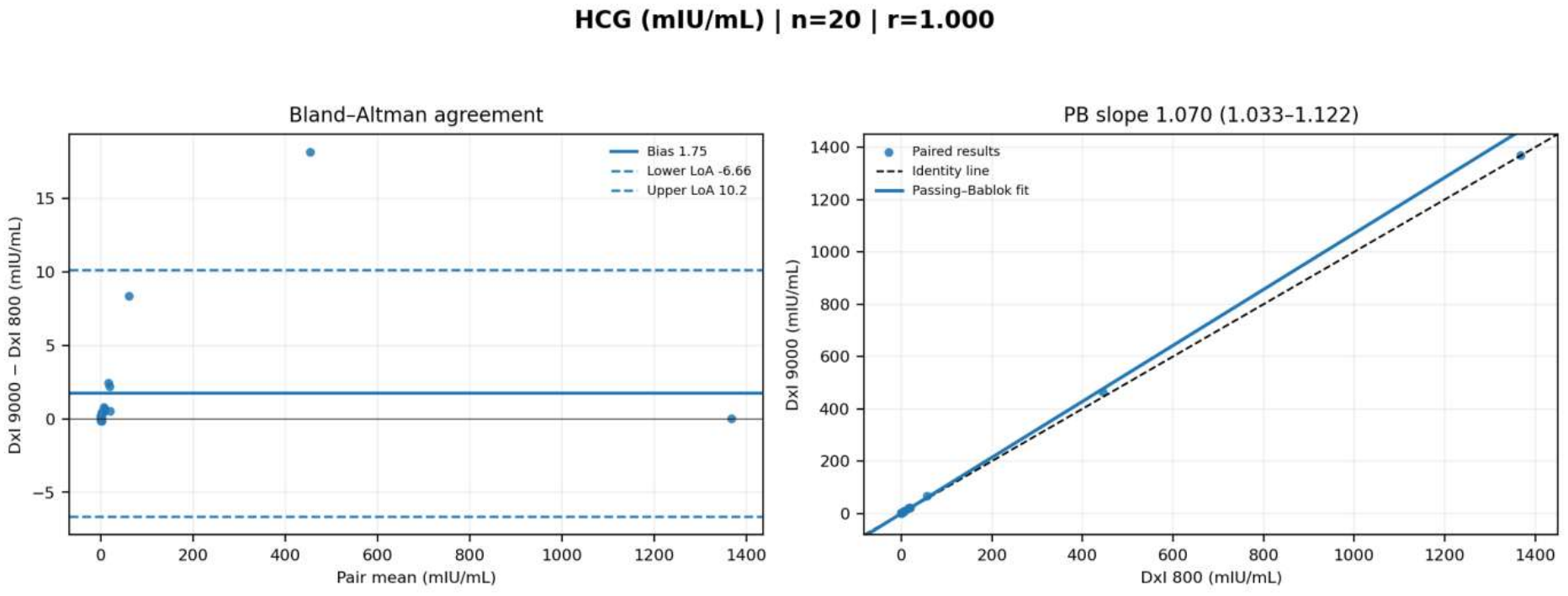
HCG (mIU/mL), n = 20.

**Figure 19.**
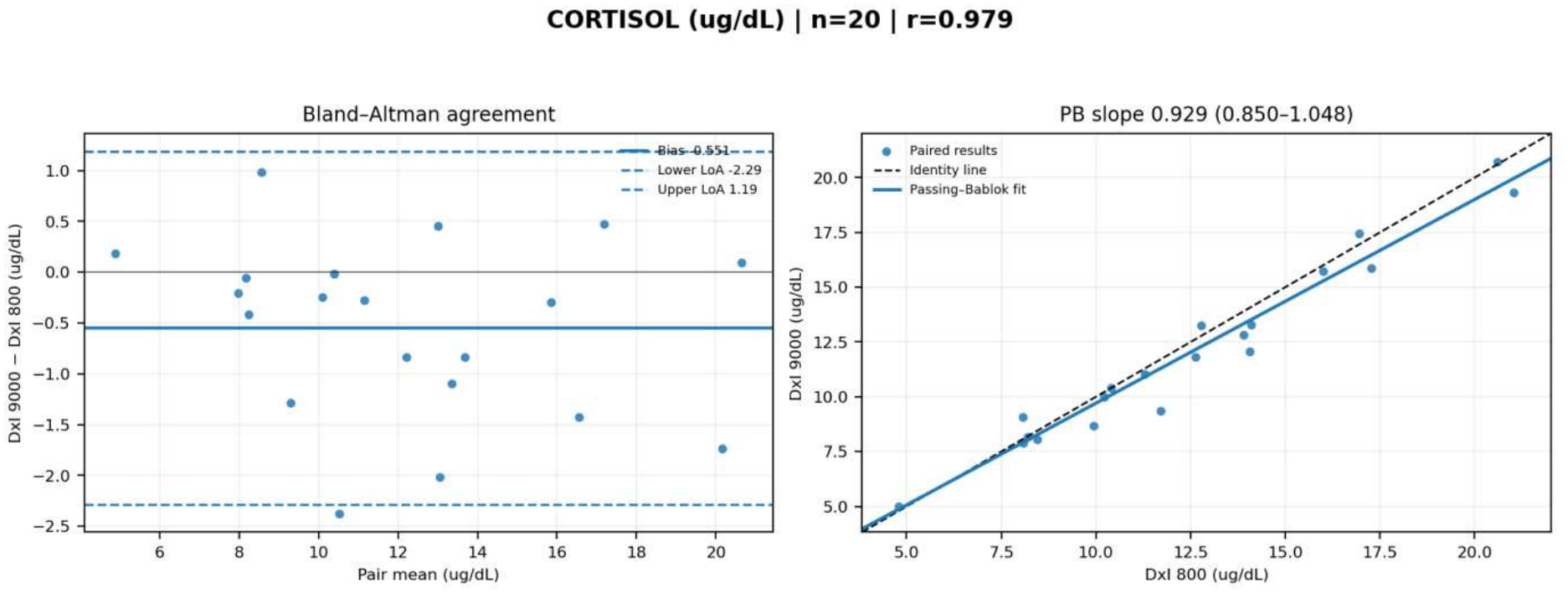
CORTISOL (ug/dL), n = 20.

**Figure 20.**
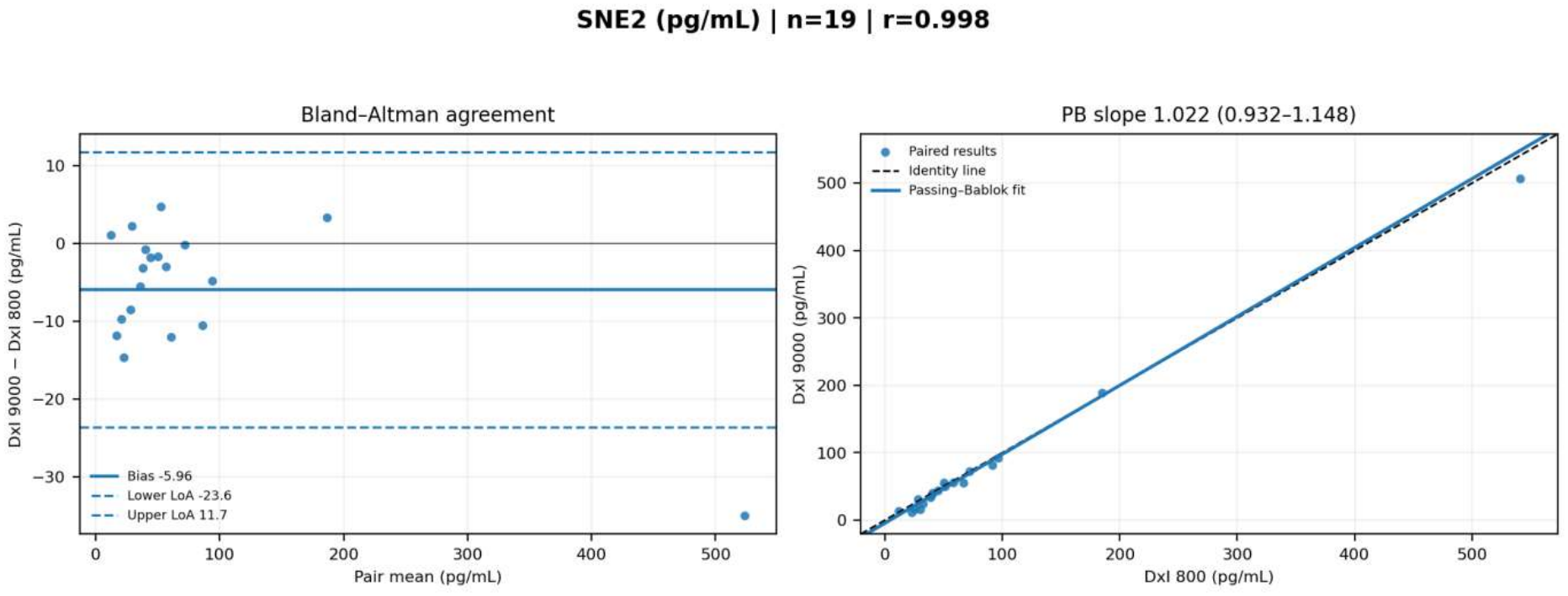
SNE2 (pg/mL), n = 19.

**Figure 21.**
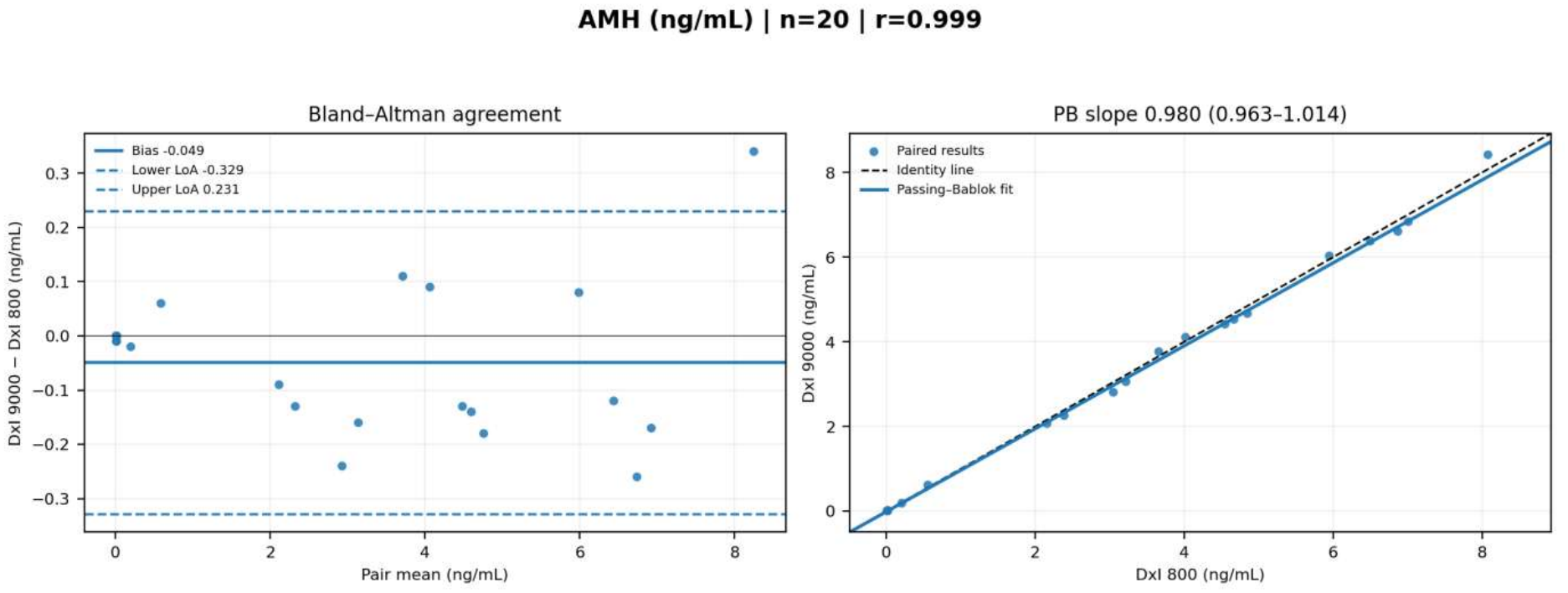
AMH (ng/mL), n = 20.

**Figure 22.**
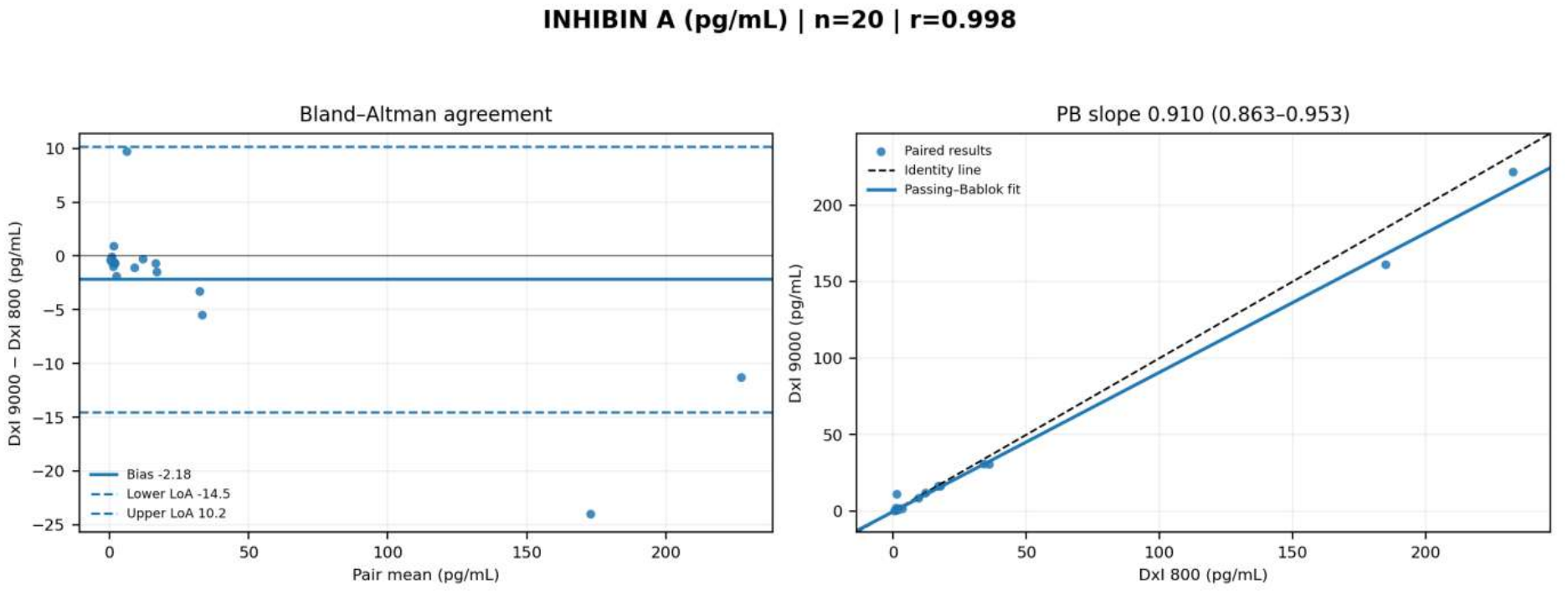
INHIBIN A (pg/mL), n = 20.

**Figure 23.**
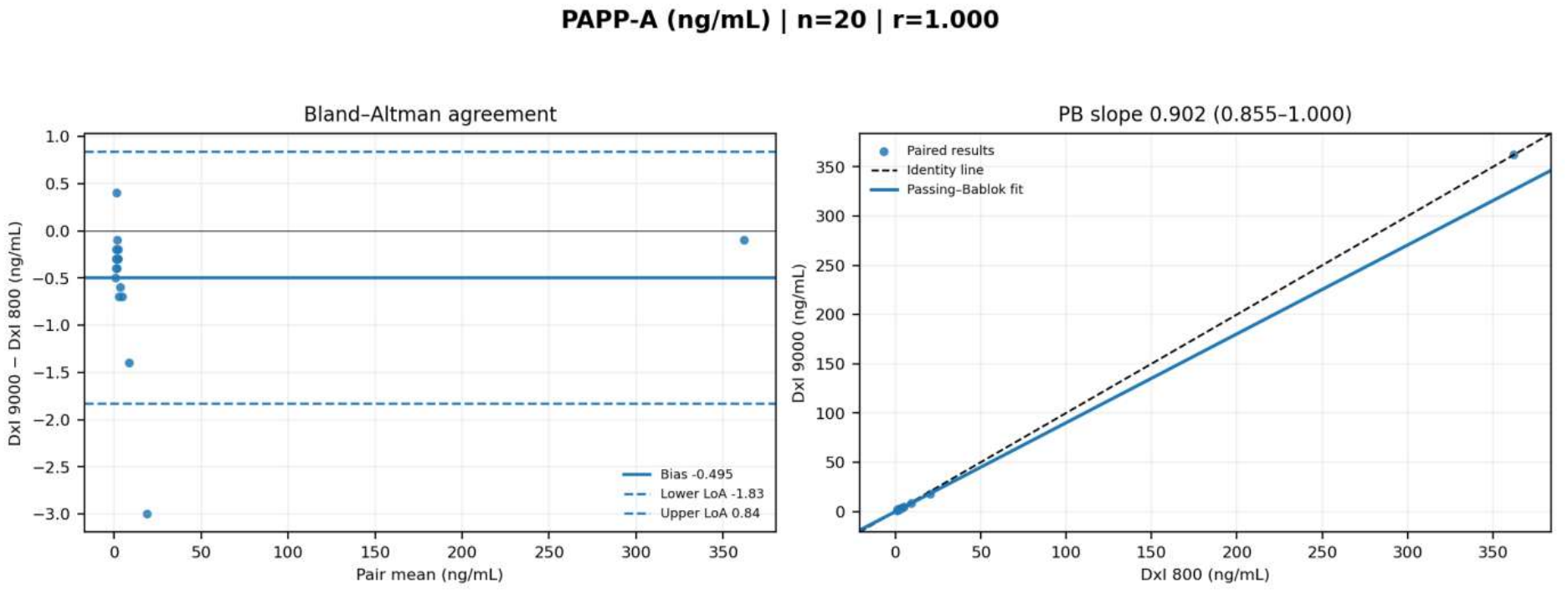
PAPP-A (ng/mL), n = 20.

**Figure 24.**
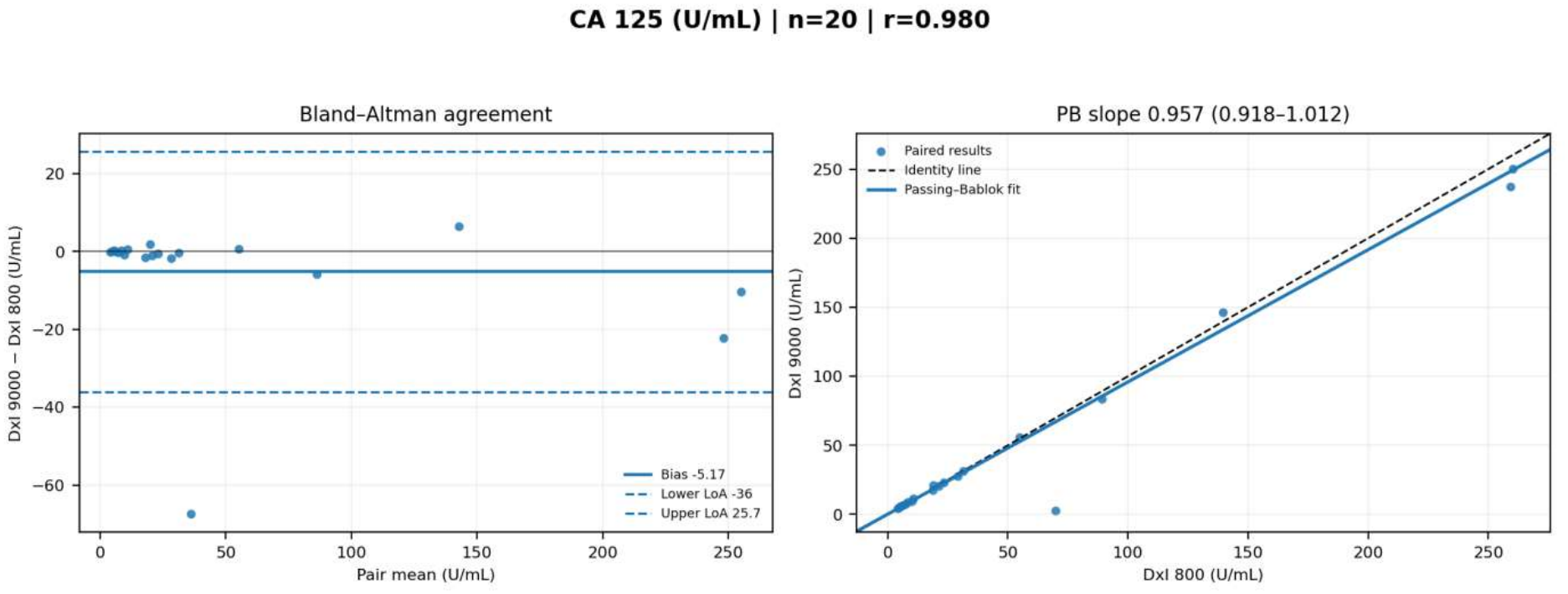
CA 125 (U/mL), n = 20.

**Figure 25.**
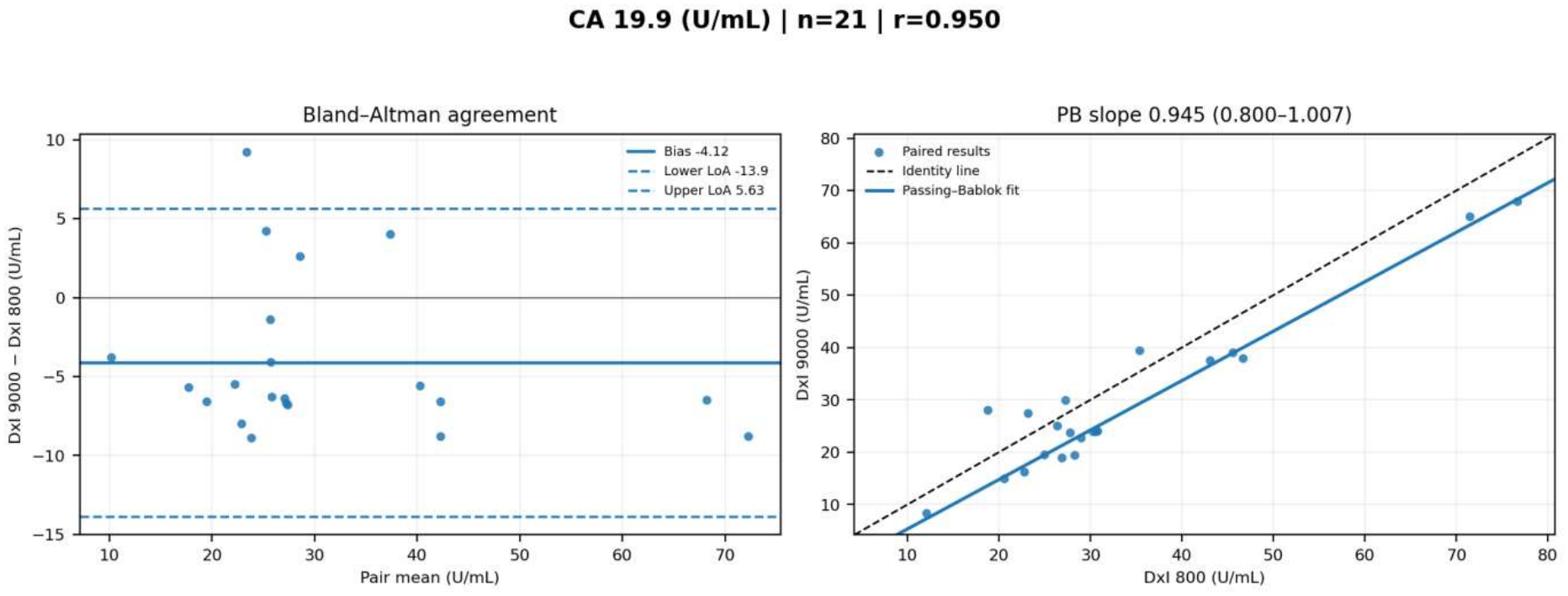
CA 19.9 (U/mL), n = 21.

**Figure 26.**
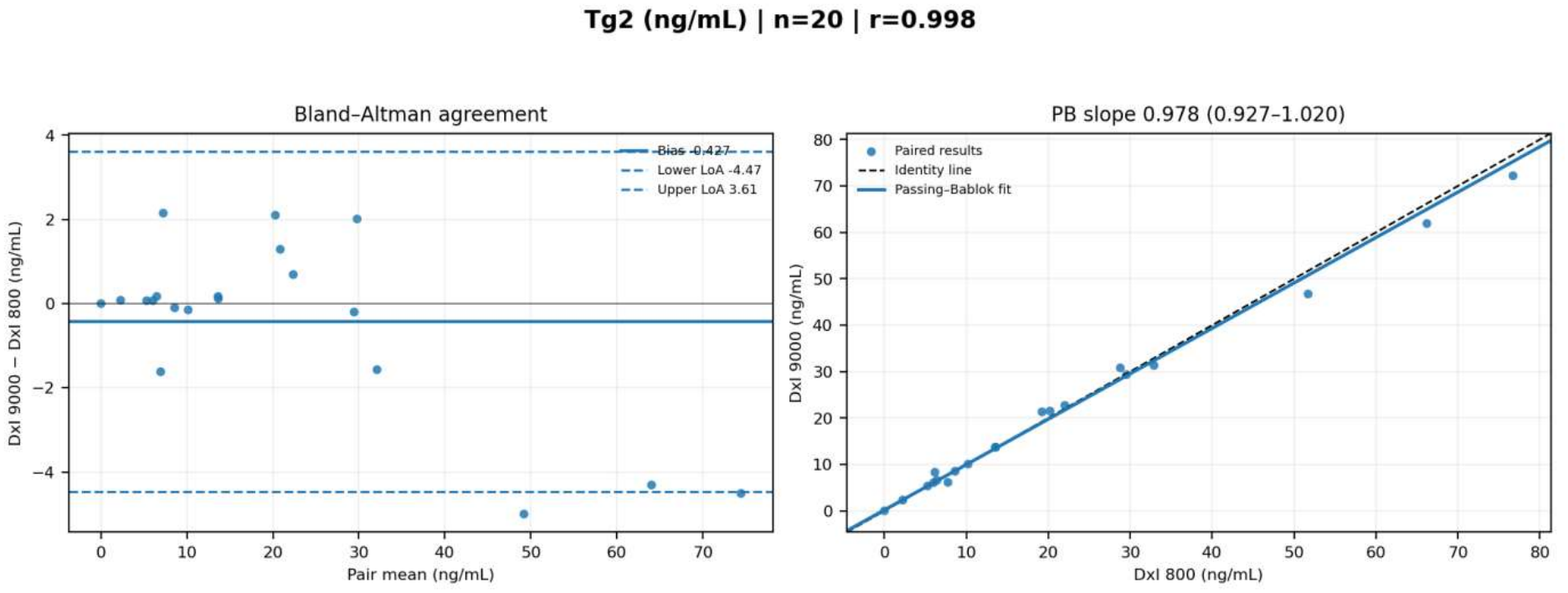
Tg2 (ng/mL), n = 20.

**Figure 27.**
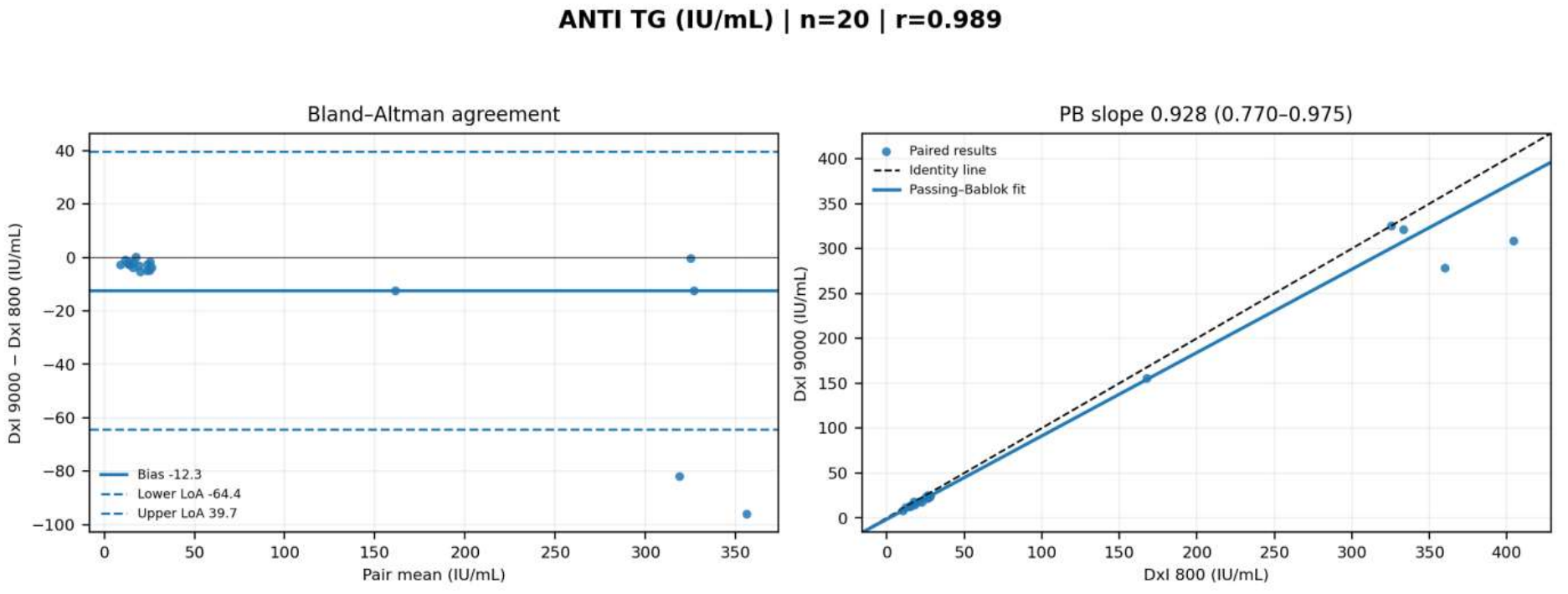
ANTI TG (IU/mL), n = 20.

**Figure 28.**
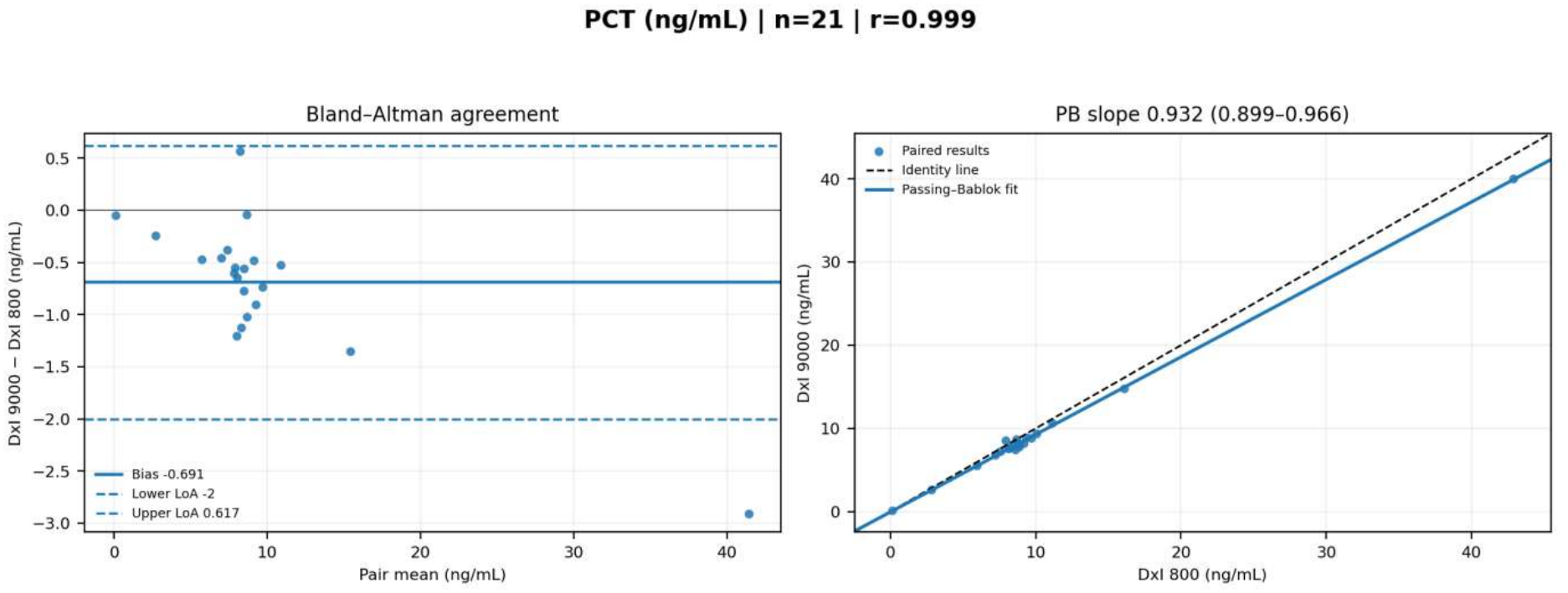
PCT (ng/mL), n = 21.

**Figure 29.**
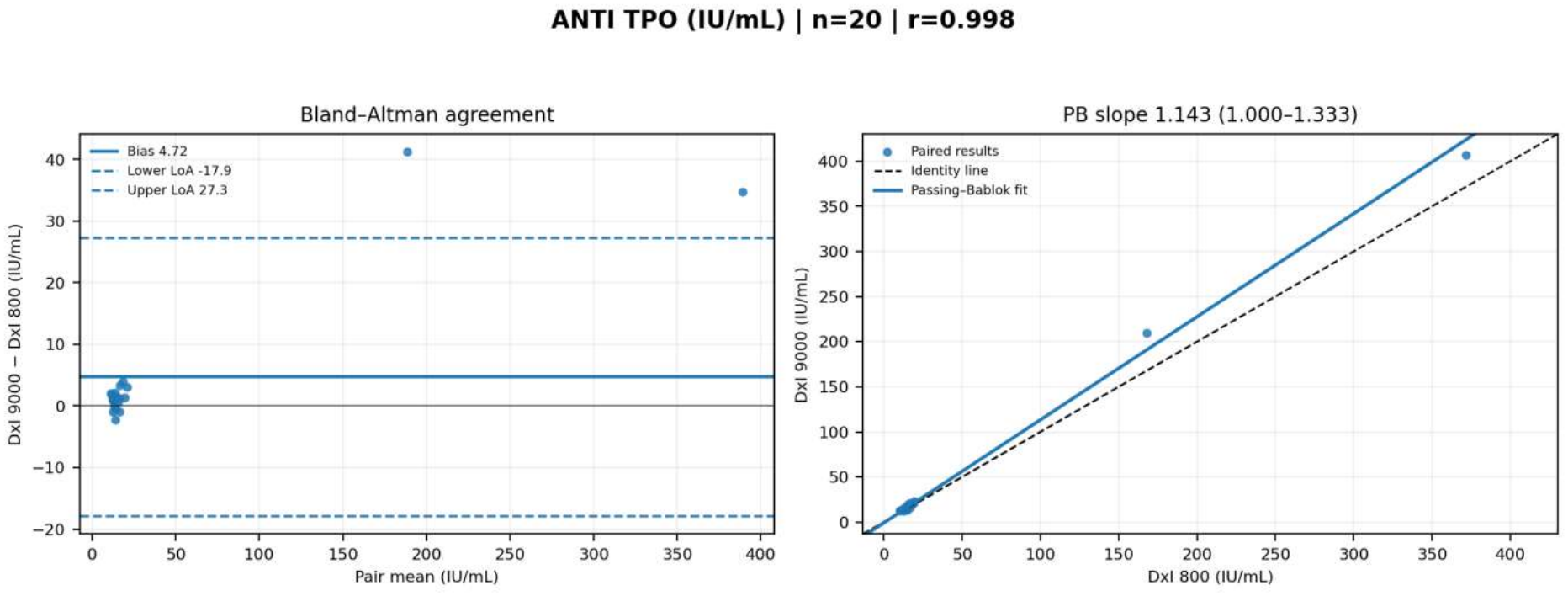
ANTI TPO (IU/mL), n = 20.

**Figure 30.**
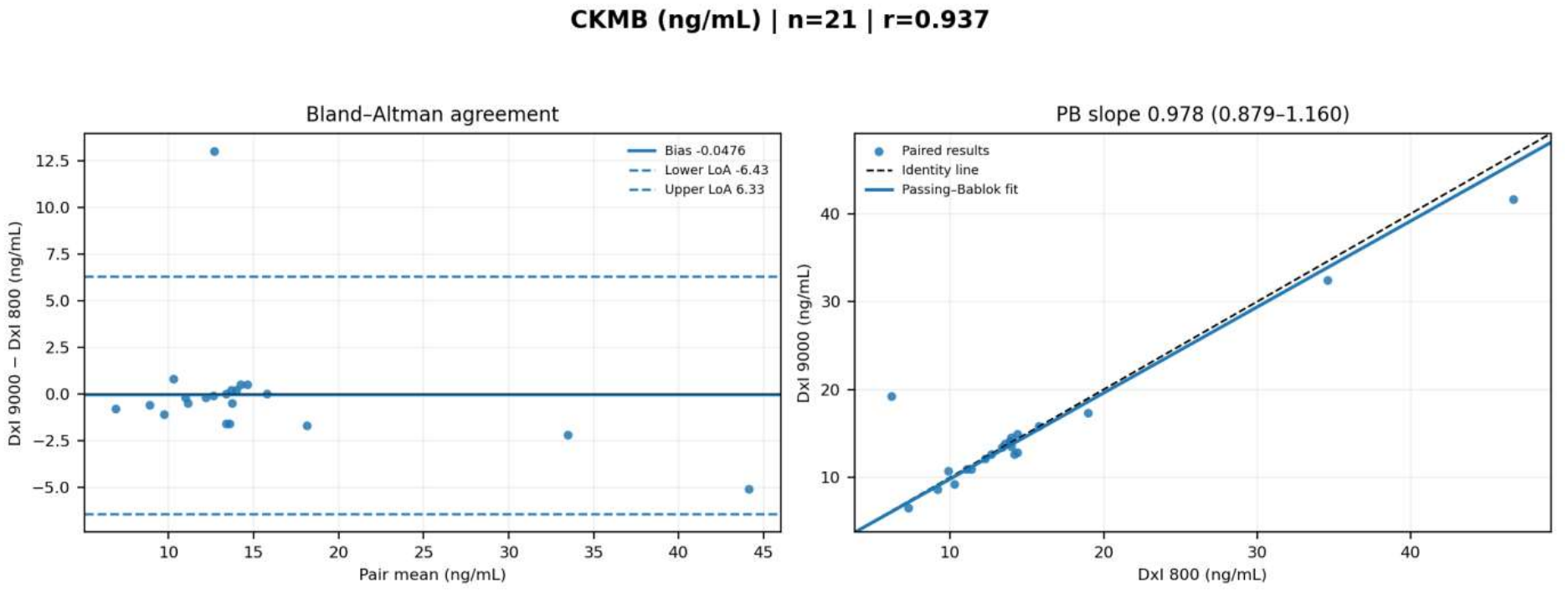
CKMB (ng/mL), n = 21.

**Figure 31.**
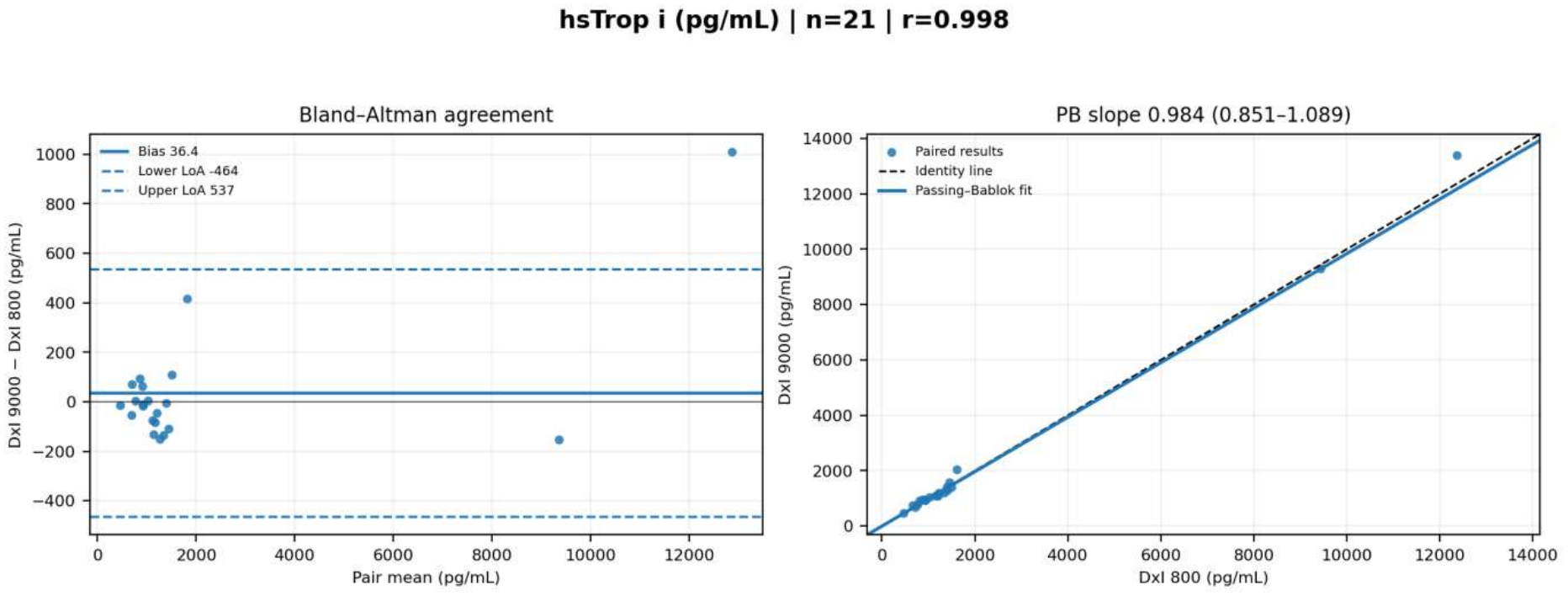
hsTrop i (pg/mL), n = 21.

**Figure 32.**
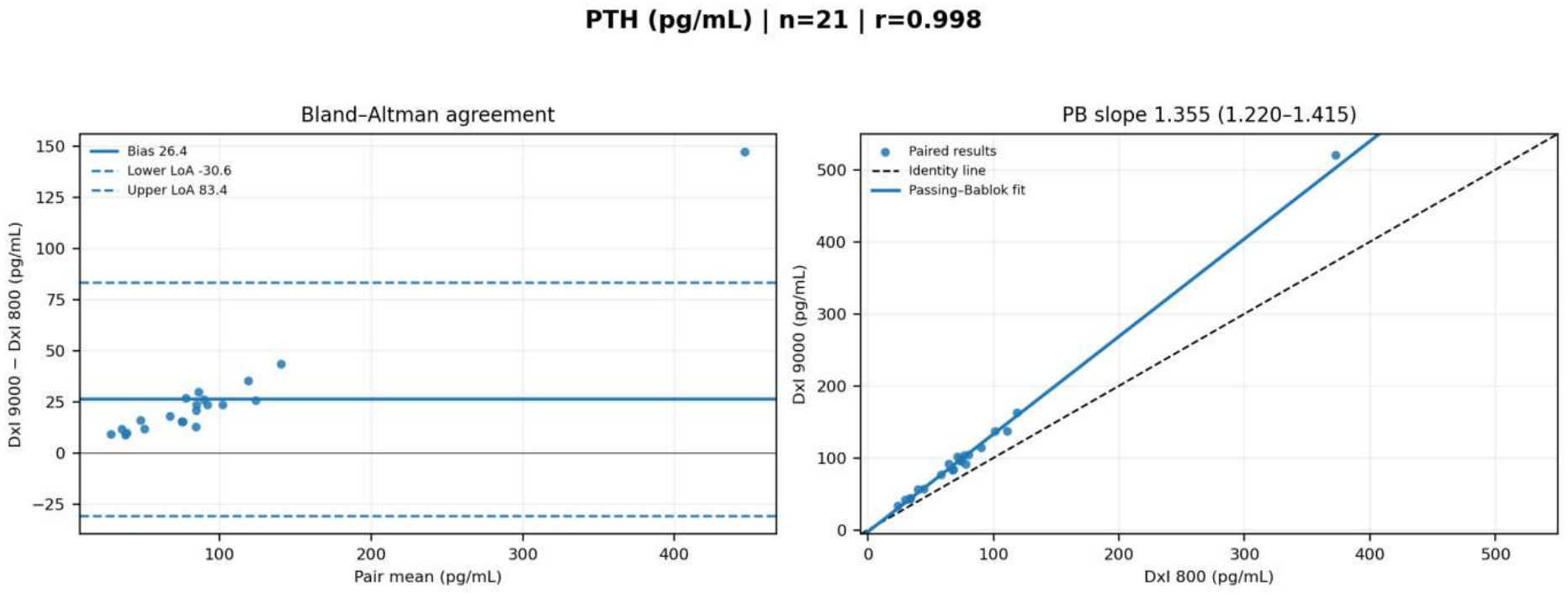
PTH (pg/mL), n = 21.

**Figure 33.**
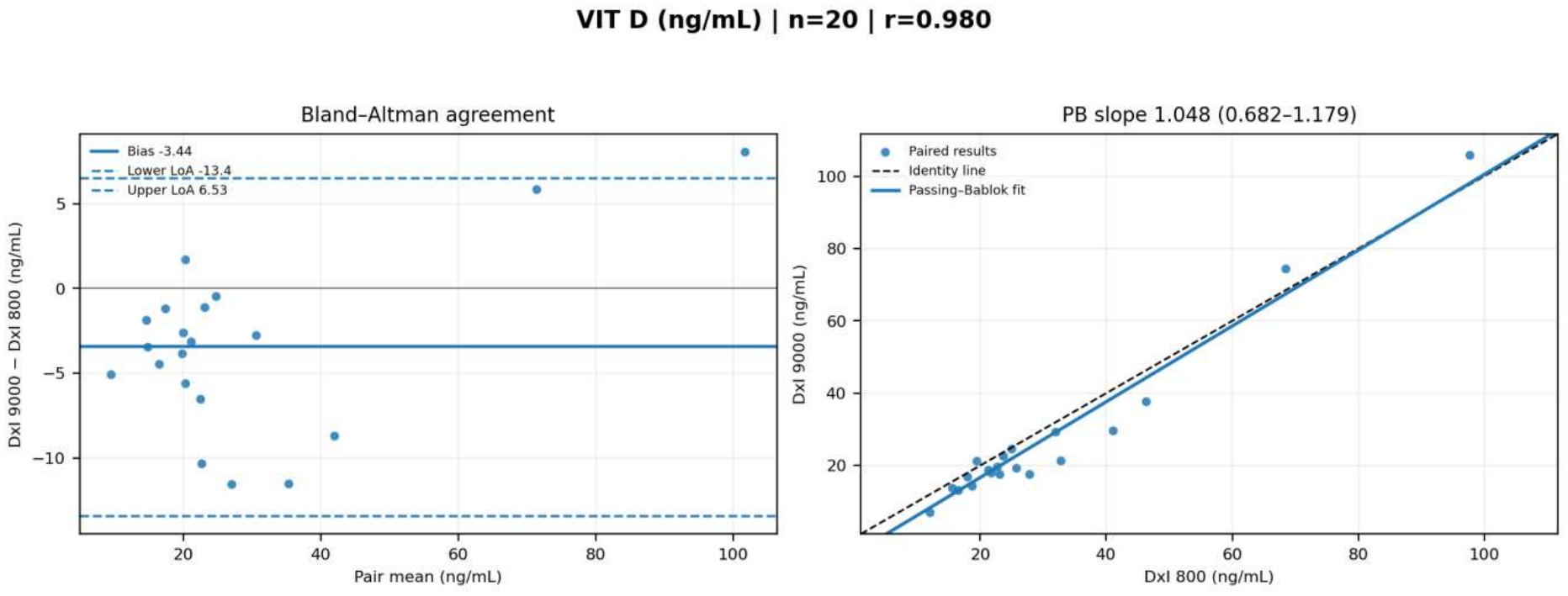
VIT D (ng/mL), n = 20.

**Figure 34.**
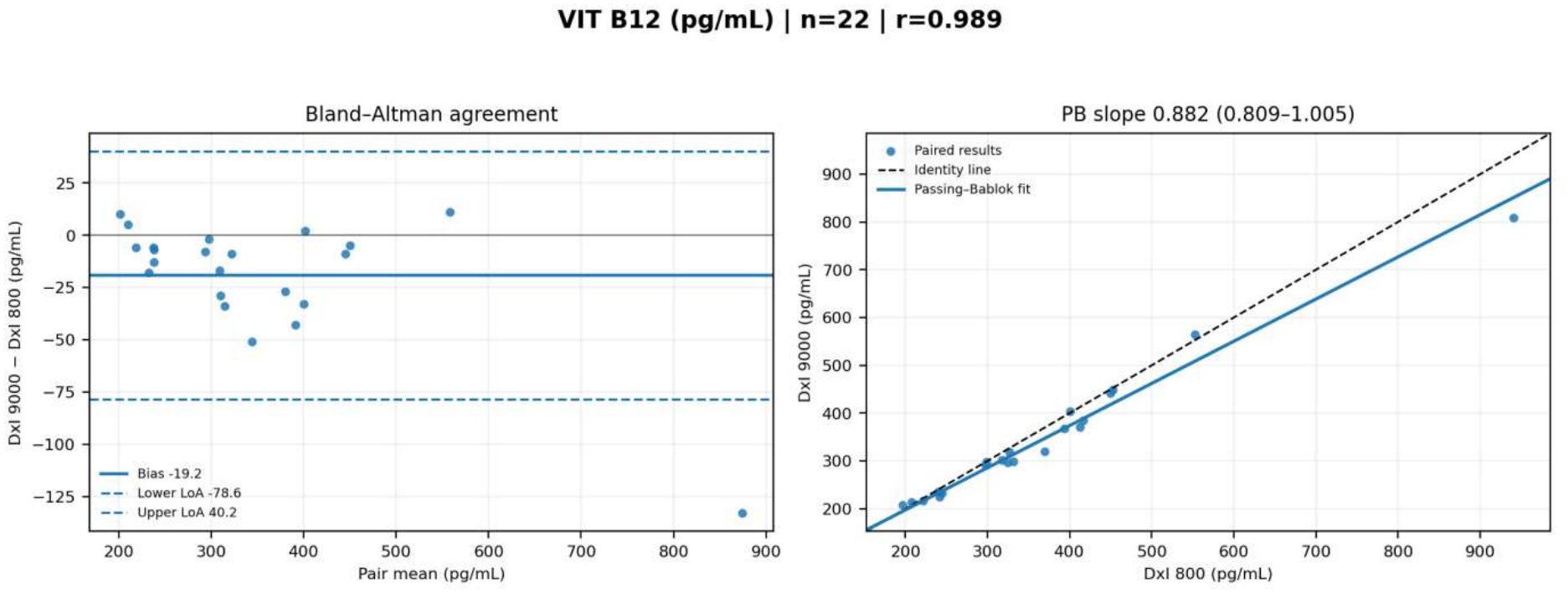
VIT B12 (pg/mL), n = 22.

**Figure 35.**
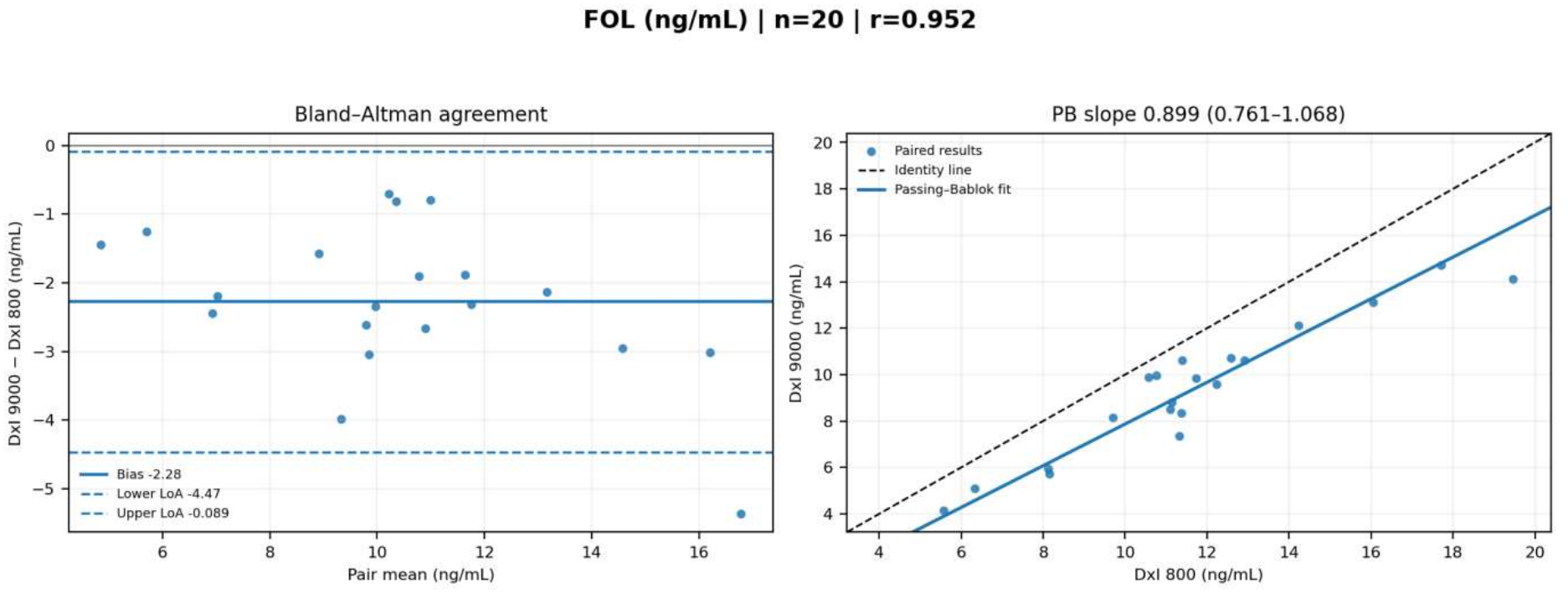
Folate (ng/mL), n = 20.

**Figure 36.**
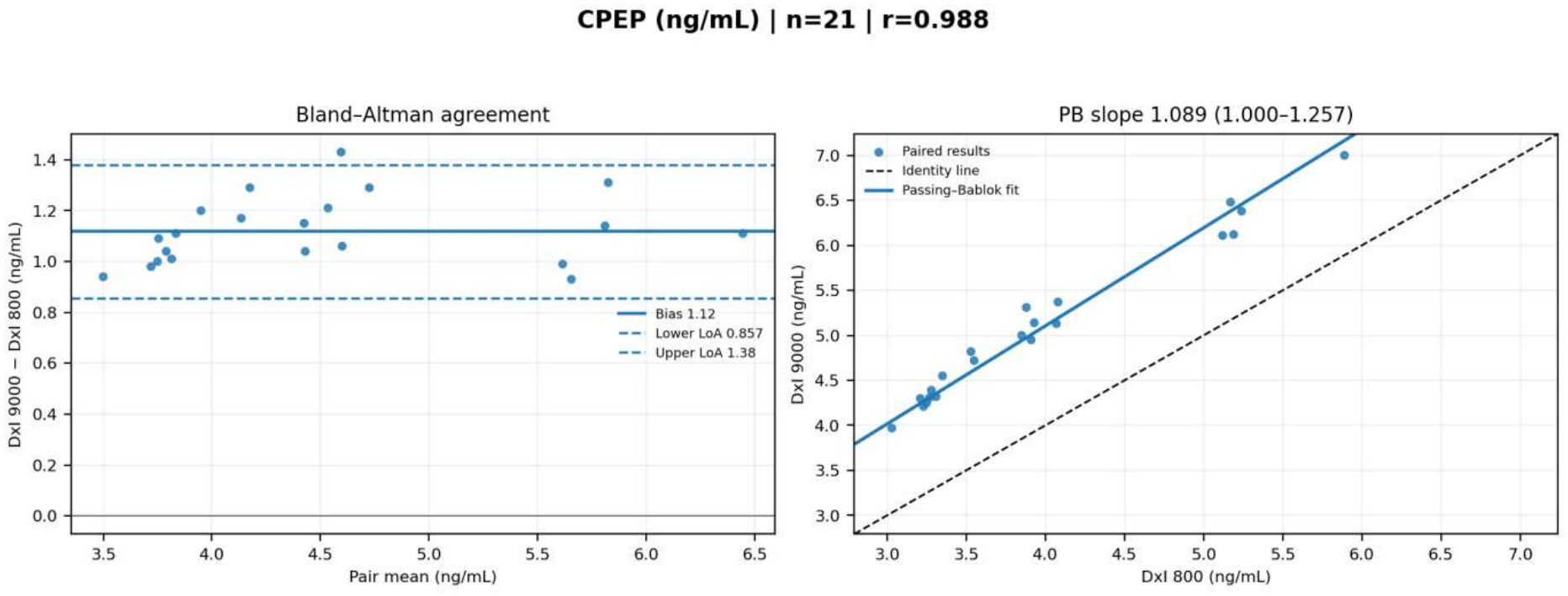
C-peptide (ng/mL), n = 21.

**Figure 37.**
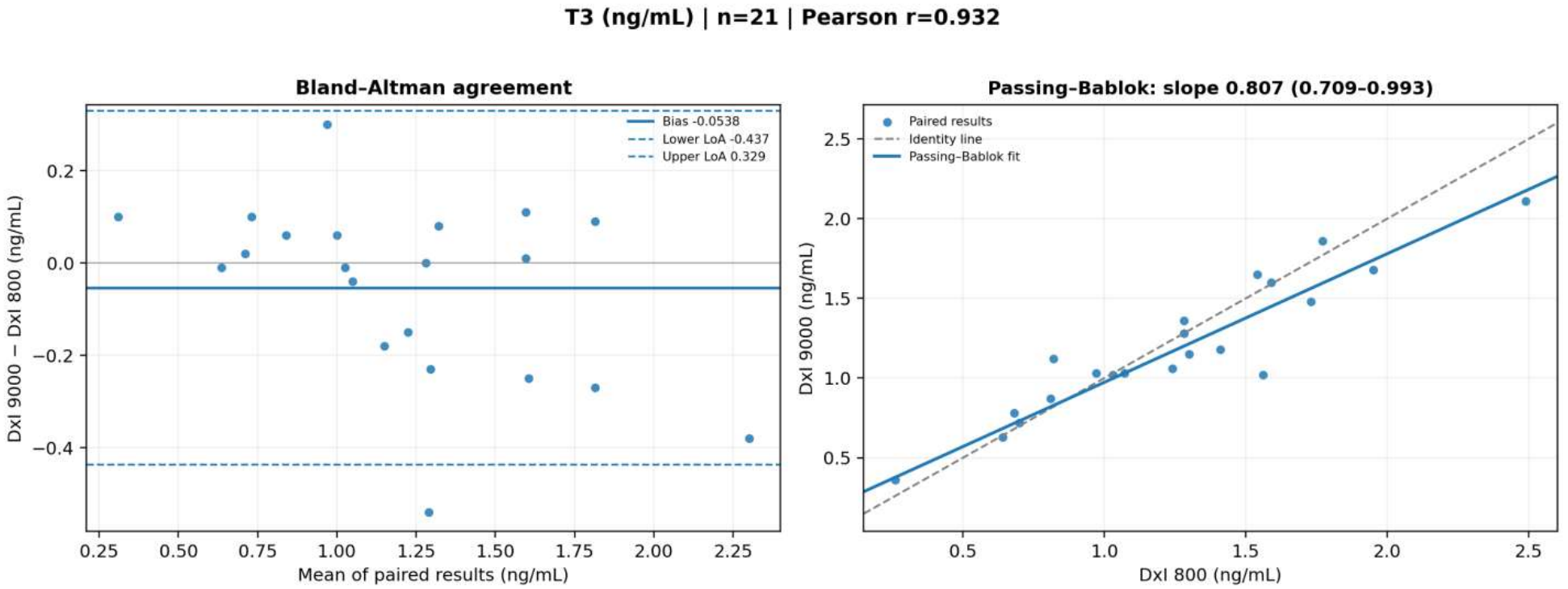
T3 (ng/mL), n = 21. Bland–Altman agreement (DxI 9000 minus DxI 800) and Passing–Bablok regression with identity line. The source T3 report is dated 2025 DEC.

**Figure 38.**
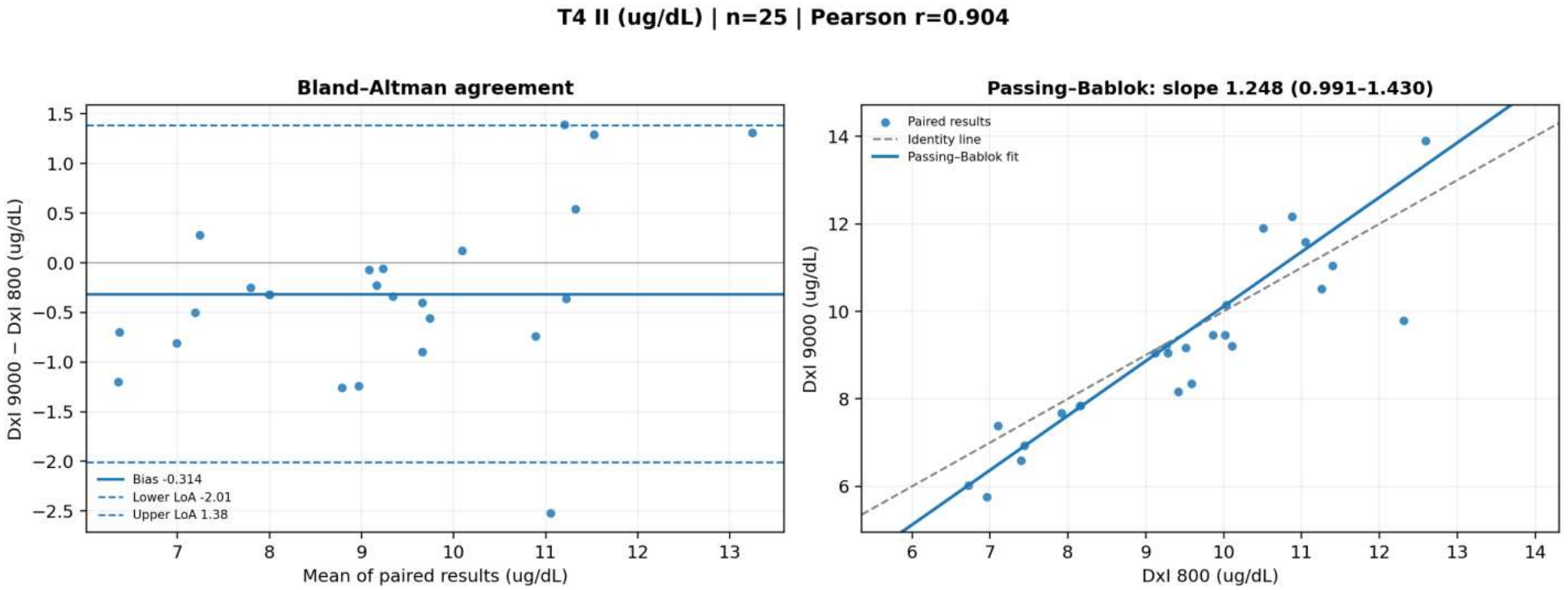
T4 II (ug/dL), n = 25. Bland–Altman agreement (DxI 9000 minus DxI 800) and Passing–Bablok regression with identity line. The source T4 II report is dated 2026 MARCH.

## Discussion

### Why Lumi-Phos PRO matters

The main analytical feature of Lumi-Phos PRO is the speed at which it generates a chemiluminescent signal. A faster signal-generation phase can shorten the time the detector spends reading the reaction, while a stronger signal relative to background may make small analyte-related changes easier to distinguish. Both features are relevant to assays that measure low concentrations and to workflows in which STAT results are time-critical. The reported reduction in false reactivity associated with endogenous ALP is also important because it addresses a specific source of analytical interference, rather than simply increasing signal intensity [1].

Manufacturer studies of TSH, hsTnI and PCT, together with reduced-volume evaluations of TSH, β-hCG and PSA, illustrate how substrate chemistry can work alongside improved detection and fluid-handling systems to support assay development [2,3]. A stronger signal may allow some assays to use less sample and reagent without losing the required analytical performance. Where demonstrated for a particular assay, this could help laboratories conserve limited specimens and obtain more tests from a reagent pack. These benefits are assay- and platform-dependent and should not be assumed to apply uniformly across the full test menu.

### Interpretation of the local paired comparison

Results from the DxI 800 and DxI 9000 were strongly associated for most assays: 31 of 36 had r ≥0.95. Agreement, however, was not uniform. The Bland–Altman plots show wider differences for hsTnI (Figure 31), PTH (Figure 32), ferritin (Figure 15) and anti-thyroglobulin (Figure 27). Folate showed a negative paired bias (Figure 35), while C-peptide showed a positive paired bias with regression confidence intervals suggesting both constant and proportional components (Figure 36). The additional T3 comparison showed a negative bias with a Passing–Bablok slope CI excluding unity (Figure 37); the T4 II comparison showed a negative mean bias and an intercept CI excluding zero, while its slope CI included unity (Figure 38). Passing–Bablok analysis suggested proportional differences in 12 assays and a constant component in 10. The complete set of plots is provided in Figures 3–38. Taken together, these findings support an assay-by-assay verification strategy rather than a single conclusion about the interchangeability of the two platforms.

A high correlation coefficient can occur even when two methods have a meaningful systematic difference. Correlation is influenced by the range of values in the sample and does not tell us directly whether the methods agree near a clinical decision threshold. Bland–Altman analysis describes the average paired difference and the dispersion of individual differences [8]. Passing–Bablok regression adds information about possible constant and proportional bias [9]. Whether those differences are acceptable must be judged against assay-specific TEa and clinical decision limits; the statistical intervals alone cannot answer that question.

The local findings therefore indicate a strong overall association, alongside differences that vary by assay. They do not establish that results can be transferred between instruments without review. Before patient reporting is moved from the DxI 800 to the DxI 9000, each assay should be assessed against the laboratory’s adopted TEa or other analytical performance specifications, relevant manufacturer claims and clinical decision limits. Assays with the largest observed shifts should be prioritized for a larger comparison that includes samples across the measuring range.

### Assay runtime: what can and cannot be concluded

The change from approximately 6.3 minutes to 1 minute refers specifically to the luminometer read period in the manufacturer’s comparison of substrates. It is one part of the assay process, not a measure of total assay runtime. The time to the first reportable result also reflects incubation, washing, sample and reagent handling, analyzer queue position and the protocol used for each assay. The 5–7 minute reductions reported for selected STAT assays in the 2026 study are useful in this context because that study measured the full interval from sample loading to result availability [4].

The evidence supports a focused conclusion: Lumi-Phos PRO is associated with faster signal acquisition, while published DxI 9000 data show shorter time-to-first-result for selected STAT assays. The laboratory should measure these endpoints locally before making claims about its own turnaround time. A verification study could include TSH, hsTnI, PCT, β-hCG and other frequently requested or urgent assays. Repeated measurements should be collected under routine workload, with sample loading, first result, result validation and final report time recorded as separate events.

### Operational implications

The reported reduction in sample and reagent requirements, the potential for more tests per pack in selected assays and the higher stated maximum throughput may improve reagent use and help conserve patient specimens [2,3,5,6]. The extent of any benefit in practice will depend on the laboratory’s assay mix and the way the analyzer is operated. Alongside nominal tests per hour, laboratories should monitor actual tests per reagent pack, expiry-related wastage, calibration and QC consumption, STAT handling, analyzer uptime, maintenance requirements and the proportion of results released through auto-verification.

## Limitations

The comparison was based on available-case samples, with 19–30 paired observations per analyte and no documented sampling plan to ensure representation across the full measuring range. The modest sample size limits the precision of agreement and regression estimates, and no modified-CUSUM linearity test was performed.

## Conclusions

The evidence reviewed suggests that Lumi-Phos PRO is an important component of the DxI 9000 analytical system. In the manufacturer’s comparison with Lumi-Phos 530, the luminometer read period was approximately five minutes shorter and signal-to-noise was reported to be 3–6 times higher. The manufacturer also reported fewer spurious elevations associated with endogenous ALP and described improved LoQ values for selected assays. When combined with the DxI 9000’s updated detection and low-volume pipetting features, the substrate forms part of a platform designed to support sensitive testing with reduced sample and reagent use in selected assays. A peer-reviewed 2026 evaluation also reported 5–7 minute reductions in STAT time-to-first-result for hsTnI, β-hCG and PCT compared with historical DxI 800 workflow data.

In the comparison, 757 analyte-specific paired observations across 36 assays showed strong correlation overall, but the Bland–Altman and Passing–Bablok analyses identified differences that varied by analyte (Figures 3–38). Folate and C-peptide showed relative differences between platform means of −19.59% and +28.19%, respectively. The added T3 and T4 II comparisons showed relative differences of −4.33% and −3.33%, respectively, but T3 showed a proportional difference by Passing–Bablok analysis and T4 II showed a constant component. These findings support local, assay-specific verification before changing reporting workflows. They do not demonstrate universal clinical equivalence, and they do not show that all platform-level improvements result from Lumi-Phos PRO alone.

## Recommendations for a follow-up local verification

- A larger, formal paired method-comparison study should be completed across the measuring range for each assay. Priority should be given to assays with the largest observed mean shifts, including PTH (Figure 32), C-peptide (Figure 36), prolactin (Figure 8), folate (Figure 35), FSH (Figure 7), progesterone (Figure 13), anti-thyroglobulin (Figure 27), CA 19.9 (Figure 25), ferritin (Figure 15), vitamin D (Figure 33), anti-TPO (Figure 29), testosterone (Figure 14) and PSA (Figure 10). T3 (Figure 37) and T4 II (Figure 38) should also undergo follow-up verification because the newly added comparisons indicate potential regression-related differences and were sourced from later-dated reports.
- Estimate constant and proportional bias using an appropriate regression method, such as Deming or Passing–Bablok regression, and complement this with Bland–Altman analysis. Report confidence intervals and assess bias at clinically relevant decision concentrations.
- Assess repeatability and within-laboratory precision at a minimum of two or three QC levels over multiple days, using different reagent and calibrator lots and operators where appropriate. For assays in which low-end performance is important, verify LoB, LoD, LoQ and the analytical measuring range.
- Measure turnaround time directly for both routine and STAT workflows. Record the time of sample loading, aspiration, first result, result validation and final report separately, and collect enough observations to reflect normal laboratory workload.
- Compare actual reagent consumption, tests obtained per pack, sample volume, calibration and QC frequency, downtime, maintenance time and repeat-test rates before and after implementation.

## Data Availability

All data produced in the present study are available upon reasonable request to the authors

